# Plasma redox profiles in healthy term Nigerian neonates and pharmacodynamic modulation by intravenous N-acetylcysteine in perinatal asphyxia: A multicentre, double-blind, randomised controlled trial

**DOI:** 10.64898/2026.12.19.26371025

**Authors:** Victor Ayodeji Ayeni, Faith Chidiebube Ogbonnaya, Iyabode Olabisi Florence Dedeke, Tinuade Adetutu Ogunlesi, Adesola Olubunmi Adekoya, John Osaigbovoh Imaralu, Adebayo Adekunle Akadri, Akinmade Adepoju, Adesola Oyelese, Kolawole Sunday Oritogun, Olumide Adetokunbo Abiodun, Oluwaseun Abiodun Anifowose, Olusoji Edward Jagun, Adewale Mukaila Alayo, Idayat Omobolaji Oguntade, Omotayo Felicia Salami, Oluwole Fiwawola Olatunji, Mary Umoh Thompson, Fatai Adekunle Gbadebo, James Kweku Renner

## Abstract

Perinatal asphyxia remains a major cause of neonatal death in sub-Saharan Africa, where therapeutic hypothermia is rarely feasible and showed no benefit in low-resource trials. Intravenous N-acetylcysteine (NAC) is an accessible redox modulator, yet West African neonatal redox benchmarks and human redox-response data without cooling are lacking. Within a six-centre, double-blind, randomised, placebo-controlled trial in Ogun State, Nigeria (PACTR202409657658949), 120 audited plasma samples from 61 term neonates were analysed: 51 healthy newborns sampled at 0 and 24 h (84 samples), and 10 asphyxiated neonates randomised 1:1 to intravenous NAC (25 mg/kg every 12 h for six doses starting within 4–6 h) or placebo sampled at 0, 24, 72, and 120 h (36 samples). Reduced glutathione, total malondialdehyde (MDA), superoxide dismutase (T-SOD), catalase, glutathione peroxidase, NFE2L2 (NRF2), and NF-κB (RELA) were assayed. Normative and cross-cohort analyses used undiluted, non-lysed assays; longitudinal 24–72 h and 24–120 h effects used constrained longitudinal data analysis with Kenward–Roger degrees of freedom, exact permutation tests, and Bayesian posteriors. In healthy newborns, oxidative and enzymatic markers remained stable across 0–24 h while NRF2 rose modestly (median 0.76 to 0.97 ng/mL, p = 0.0954). Asphyxiated neonates showed elevated birth NF-κB (p = 0.0434; van Elteren p = 0.0268) and 24 h T-SOD (p = 0.0043); admission lactate predicted 24 h total MDA (ρ = +0.673, p = 0.0330). Across 24–120 h, NF-κB fell in all four paired NAC neonates (−6.14 ng/mL) versus universal placebo rebound (+4.22 ng/mL; difference −10.36 ng/mL, 95% CI −19.85 to −0.86; permutation p = 0.0079; P[benefit] = 98.1%), while total MDA was lower in NAC (geometric mean ratio 0.50, p = 0.0617; non-lysed 0.59, p = 0.0934). In conclusion, these findings establish preliminary West African neonatal redox benchmarks and demonstrate sustained anti-inflammatory and anti-peroxidative target engagement by standalone intravenous NAC under normothermic care.

**Trial registration:** Pan African Clinical Trial Registry (pactr.samrc.ac.za), PACTR202409657658949.

## Introduction

Intrapartum-related hypoxic events remain one of the leading causes of neonatal mortality and acquired childhood disability worldwide, accounting for roughly 11.6% of under-five deaths globally with sub-Saharan Africa bearing almost half of global deaths from perinatal asphyxia [1,2]. In Nigeria, hospital-based cohorts consistently report high case fatality and neurodevelopmental morbidity among term newborns admitted with perinatal asphyxia and hypoxic-ischaemic encephalopathy (HIE) [3]. While therapeutic hypothermia reduces death and major disability in high-income neonatal intensive care units, the multicentre HELIX randomised controlled trial in South Asia found that whole-body cooling failed to reduce mortality or neurodevelopmental impairment in low- and middle-income hospital settings and was associated with higher mortality [4]. Even where cooling is attempted, the cost of servo-controlled equipment, unstable electricity supply, and nurse-to-patient staffing constraints restrict routine use across most public hospitals in Nigeria. In a recent systematic review and meta-analysis of pharmacologic neuroprotective agents tested without hypothermia in low- and lower-middle-income countries, only one of twelve randomised trials came from Africa, and none had evaluated intravenous N-acetylcysteine (NAC) [5].

Hypoxic-ischaemic brain injury evolves over hours to days, opening a practical window for bedside pharmacologic intervention. Transition from the relatively hypoxic intrauterine environment to room air at birth normally triggers a controlled burst of reactive oxygen species (ROS) that healthy term newborns buffer through coordinated enzymatic and thiol defences [6,7]. When prolonged intrapartum hypoxia-ischaemia is followed by resuscitation and reperfusion, mitochondrial electron-transport failure, xanthine oxidase activation, and intracellular calcium overload drive excess superoxide generation, lipid peroxidation, and secondary energy failure over the first 24 to 72 hours of life [6,8]. Two redox-sensitive transcription factors govern how cells respond to this insult: nuclear factor erythroid 2-related factor 2 (NFE2L2/NRF2) induces endogenous antioxidant and glutathione-synthesising enzymes, whereas nuclear factor kappa-B (NF-κB/RELA) amplifies pro-inflammatory cytokine cascades that sustain secondary neuronal injury [9]. Crosstalk between these two pathways determines whether oxidative stress resolves or escalates into prolonged neuroinflammation [9]. In West African newborns, glucose-6-phosphate dehydrogenase (G6PD) activity adds an important regional layer to this biology, because the pentose phosphate pathway supplies the NADPH required to regenerate reduced glutathione (GSH) from glutathione disulphide [10].

N-acetylcysteine is an inexpensive, widely available, heat-stable intravenous thiol that crosses the blood–brain barrier, supplies rate-limiting L-cysteine for *de novo* glutathione synthesis, generates cytoprotective sulfane-sulfur species, and dampens redox-sensitive NF-κB activation [11,12]. Early-phase human studies in high-income settings showed that intravenous NAC has predictable gestational-age-dependent pharmacokinetics in neonates [13] and rapidly replenishes central nervous system glutathione measured by magnetic resonance spectroscopy (MRS) in cooled infants with moderate-to-severe HIE, alongside reductions in circulating lipid peroxidation products [14,15]. However, those studies were conducted alongside therapeutic hypothermia in North American cohorts and lacked a randomised placebo arm. It has not been established whether intravenous NAC alone – given within 4 to 6 hours of birth under standard normothermic neonatal care in sub-Saharan Africa – engages systemic antioxidant, anti-peroxidative, and transcriptional redox pathways over the first five days of life.

Another obstacle to running translational redox trials in Africa is the lack of local normative neonatal data. Circulating concentrations of reduced glutathione, malondialdehyde (MDA), antioxidant enzymes, and redox regulatory proteins vary across analytical platforms, specimen handling protocols, and ethnic or nutritional backgrounds [7]. Interpreting post-asphyxia biochemical derangements or checking whether an experimental antioxidant restores normal postnatal physiology requires comparator values generated on the same assays, under identical pre-analytical conditions, in healthy term newborns from the same population.

A prospective translational biochemical study was therefore nested within the Seed phase of a six-centre, double-blind, randomised, placebo-controlled trial of intravenous NAC in Ogun State, Nigeria (PACTR202409657658949). Clinical safety, neurological recovery, and quantitative cranial neuroimaging outcomes from the randomised cohort are reported in a separate companion manuscript. This study had three specific objectives: first, to characterise birth (0 h) and 24-hour postnatal plasma redox distributions and early extrauterine adaptation in a non-randomised cohort of healthy term Nigerian neonates; second, to identify acute redox-inflammatory perturbations in perinatal asphyxia and test their coupling with cord acid-base severity, Apgar scores, and screening G6PD activity; and third, to evaluate the longitudinal redox and inflammatory biomarker responses to intravenous NAC versus placebo across both the active on-treatment period (24–72 h) and the extended post-baseline washout period (24–120 h).

## Materials and methods

### Study design, setting, registration, and ethical approval

This translational biochemical study was conducted within the Seed phase of a prospectively registered, multicentre, parallel-group, double-blind, randomised, placebo-controlled clinical trial (Pan African Clinical Trial Registry: PACTR202409657658949) across six public and faith-based referral hospitals in Ogun State, South-Western Nigeria: Babcock University Teaching Hospital (BUTH), Ilishan-Remo; Olabisi Onabanjo University Teaching Hospital (OOUTH), Sagamu; Federal Medical Centre (FMC), Abeokuta; Sacred Heart Hospital (SHH), Lantoro, Abeokuta; Oba Ademola Maternity Hospital (OAH), Ijemo, Abeokuta; and State Hospital (SHA), Ijaye, Abeokuta. Participant recruitment ran from 16 March to 29 October 2026 (final asphyxiated neonate enrolled 1 October 2026; final healthy reference control enrolled 29 October 2026). Active Seed-phase screening closed on 10 November 2026 on a pre-planned administrative grant date, blind to outcome data, to inform a Proof-of-Concept scale-up trial. Database lock and formal unblinding were completed in November 2026. The full ethics-approved multicentre study protocol is provided in S1 Protocol and openly archived on Zenodo.

Statewide ethical approval covering all six participating hospitals was obtained from the Ogun State Health Research Ethics Committee (OGHREC/467/2025/931/APP; valid 9 February 2026 to 8 February 2027), alongside institutional approvals from Babcock University HREC (BUHREC 007/25NB), OOUTH HREC (OOUTH/HREC/04/0015/E259/2025AP), FMC Abeokuta HREC (FMCA/470/HREC/01/2025/76), and Sacred Heart Hospital HREC (SHH/EC/EA/01/04/25). Written informed consent was obtained from parents or legal guardians before enrolment. Parallel whole-blood aliquots stabilised in DNA/RNA Shield were archived at −80°C for a separate deferred RT-qPCR transcriptomic sub-study and are outside the scope of this plasma biomarker report.

### Cohort architecture, eligibility, randomisation, and intervention

All enrolled participants were inborn term neonates (estimated gestational age 37–42 completed weeks; birth weight ≥ 2,500 g) screened at birth for G6PD activity using a point-of-care analyser (STANDARD G6PD, SD Biosensor, Suwon, South Korea). The study architecture separated two distinct strata across 61 unique assayed neonates contributing 120 quality-controlled plasma specimens processed in two centralised analytical runs (Batch 1: 87 samples from 41 neonates; Batch 2: 33 samples from 20 neonates).

Non-randomised healthy reference cohort (N = 51 neonates; 84 plasma samples): Apparently healthy term newborns with 5-minute Apgar scores ≥ 7, normal point-of-care G6PD activity, and uncomplicated deliveries were enrolled solely as an observational reference cohort (not as a third randomised trial arm) to define local 0 h (cord) and 24 h postnatal plasma redox distributions, evaluate early postnatal adaptation, and benchmark asphyxia derangements and Day 5 normalisation. Thirty-three controls contributed paired 0 h and 24 h samples (66 specimens), 14 contributed 0 h-only samples (owing to early postnatal hospital discharge or illegible 24 h cryovial labels after ultra-low temperature storage), and 4 contributed 24 h-only samples (whose 0 h cryovial labels had become illegible in ultra-low storage, verified as missing completely at random). One additional healthy control recorded in REDCap had no retrievable laboratory specimens (cryovial labels had become illegible in ultra-low storage) and was excluded from biochemical analyses.

Randomised perinatal asphyxia cohort (N = 10 neonates; 36 plasma samples): Eligible inborn term neonates met at least two of three perinatal asphyxia criteria: (i) 5-minute Apgar score ≤ 5; (ii) positive-pressure ventilation for ≥ 2 minutes at birth; or (iii) umbilical cord or early postnatal blood gas within 60 minutes of birth showing pH ≤ 7.00, base excess ≤ −12 mmol/L, or blood lactate > 10.0 mmol/L (i15 Blood Gas Analyser, EDAN Instruments, Shenzhen, China). Exclusions were clinical chorioamnionitis, early-onset sepsis or maternal TORCH infection, maternal peripartum systemic antioxidant or chronic corticosteroid therapy, inherited bleeding disorders, point-of-care G6PD deficiency, baseline coagulopathy (prothrombin time > 18 s) or refractory hypotension (mean arterial pressure < 40 mmHg) prior to Dose 1, major congenital malformations, meconium aspiration syndrome, maternal HBsAg/HIV positivity, or lack of written consent.

Causal treatment inference derives strictly from the 1:1 double-blind randomised comparison between intravenous NAC (n = 5; 17 plasma samples) and volume-matched 0.9% normal saline placebo (n = 5; 19 plasma samples). Allocation followed a computer-generated variable permuted-block sequence (block sizes 4 and 6) held centrally by an investigator independent of clinical care. Site teams telephoned the central allocator, who instructed the hospital pharmacist directly to prepare identical syringes labelled solely with the study ID. Neonates in the NAC arm received intravenous NAC 25 mg/kg/dose infused over 60 minutes every 12 hours for six doses, targeting initiation within 4–6 hours of birth (freshly reconstituted after Dose 3 due to 24-hour stability).

Both arms received uniform standard supportive normothermic NICU care, as therapeutic hypothermia was unavailable. Parents, clinicians, nurses, laboratory staff, and analysts remained blinded until database lock. Serial blood samples were drawn at 0 h (cord/pre-dose), 24 h, 72 h, and 120 h. One placebo neonate had Doses 4–6 withheld after Dose 3 under prespecified coagulation safety rules (asymptomatic prothrombin time 40.9 s at 35 h, which resolved after fresh frozen plasma and vitamin K₁ without bleeding), while continuing scheduled blood sampling under the treatment-policy intention-to-treat (ITT) estimand. One NAC-arm neonate was retained in primary ITT analyses (N = 10) and excluded from Per-Protocol (PP) sensitivity analyses (N = 9: 4 NAC, 5 Placebo) owing to the identification of maternal HIV exposure after enrolment.

### Specimen handling, ultra-low cold-chain, and pre-analytical quality control

Adhering to neonatal blood-volume safety limits (≤ 3% of circulating blood volume per 24 h), 2 mL of blood was collected into lithium-heparin tubes, centrifuged at 3,000 rpm for 10 minutes, aliquoted into cryovials, and frozen at −20°C at participating sites. Frozen aliquots were transported in dry ice (−78.5°C) inside insulated dry-ice coolers (Igloo Products Corp., Katy, TX, USA) continuously monitored at 5-minute intervals using ultra-low-temperature loggers (LogTag TRIL-8, LogTag Recorders, Auckland, New Zealand; alarm threshold −60°C) to the central −80°C biorepository at Babcock University prior to batch analysis.

Before unblinding, all 149 raw bench plate rows across Batches 1 and 2 were audited against REDCap clinical eligibility records and cryovial logs. Twenty-nine non-qualifying or duplicate raw plate rows (23 in Batch 1, 6 in Batch 2) were removed – comprising 23 ineligible, unlabelled, or uncollected rows (four unlabelled tubes, six inadvertently included low-G6PD neonate samples, six inadvertently included non-consented rows, one preterm infant, two maternal HBsAg-positive rows, two unrecruited mislabelled tubes, and two uncollected follow-up rows) together with six duplicate Batch 1 healthy-control plate entries – yielding 120 unique quality-controlled plasma specimens (84 healthy control and 36 randomised asphyxia specimens). Formal pre-assay visual haemolysis logging flagged three visibly haemolysed specimens: two healthy controls (one with a visibly haemolysed 0 h specimen and one with a visibly haemolysed 24 h specimen), both excluded from primary healthy reference distributions, and one Day 5 placebo specimen, which was retained in primary ITT models alongside a non-lysed 120 h sensitivity subset (n = 4 placebo, n = 4 NAC). Additionally, pre-analytical audit of Batch 2 showed that low-volume specimens requiring 1:10 pre-assay dilution on specific analyte panels (MDA/NF-κB, GSH/CAT, or T-SOD/GPx/NRF2) exhibited non-linear blank-floor amplification (2.4- to 22.3-fold elevation relative to undiluted controls on the same plates). Primary normative benchmarks (Table 2), cross-cohort observational comparisons (Table 3), and Day 5 reference-band convergence checks (Table 5) were therefore restricted on an analyte-specific basis to undiluted (dilution factor [DF] = 1), non-lysed specimens across both batches (n = 38–42 at 0 h, n = 29–31 at 24 h, and n = 25–27 complete pairs among healthy controls), while complete combined (DF = 1 and DF = 10) sensitivity tables are reported transparently in S2 Table and retained with explicit dilution-factor flags in the archived datasets.

### Biochemical assays, batch calibration, and dilution correction

All plasma analytes were measured on a calibrated microplate spectrophotometer by laboratory personnel blinded to clinical group and treatment allocation, assayed in duplicate except for Batch 2 MDA (single well per heated and unheated reaction condition owing to plasma-volume constraints). Because neonatal blood-volume limits precluded repeat plates, predefined blinded duplicate quality-control checks were applied prior to unblinding: duplicate means were used when replicates were concordant (generally CV ≤ 20%, with wider tolerance for high-background H₂O₂-subtraction catalase and absolute absorbance agreement for low-OD MDA), whereas paired wells showing sub-blank readings or pipetting/turbidity discordance defaulted to the single valid replicate, and all final values were multiplied by each specimen’s individual bench dilution factor.

Six plasma analytes – reduced glutathione (GSH), total superoxide dismutase (T-SOD), catalase (CAT), glutathione peroxidase (GPx), NFE2L2 (NRF2), and NF-κB (RELA) – were quantified using commercial assay kits from Elabscience Biotechnology (Wuhan, China), whereas plasma malondialdehyde (MDA) was measured using a colorimetric thiobarbituric acid reactive substances (TBARS) assay kit (Bridge Bio-Tech Ltd., Ilorin, Nigeria). Plasma reduced glutathione (GSH) was quantified using Ellman’s 5,5′-dithiobis-(2-nitrobenzoic acid) (DTNB) sulfhydryl method calibrated to each analytical run’s internal GSH standard curve [16], expressed in mg/L and converted to SI molar units (µmol/L; molecular weight 307.32 g/mol, conversion factor 3.254); whereas GSH was assayed later in the multi-analyte workflow after thawing during Batch 1, it was prioritised as the first assay immediately upon thawing during Batch 2 to minimise bench-queue thiol auto-oxidation. For MDA quantification in the microwell format, 50 µL of deproteinised plasma supernatant (following proportional protein precipitation and centrifugation at 3,000 rpm for 5 minutes) was reacted with 200 µL of TBA indicator solution for 45 minutes (25°C for room-temperature Free MDA; 65°C acid hydrolysis for heated Total MDA) before absorbance reading at 532 nm. Because external MDA standard curves exhibited calibration anomalies in both runs, concentrations were calculated uniformly from the TBA–MDA molar extinction coefficient (1.56 × 10⁵ M⁻¹ cm⁻¹; 36.0577 µmol/L per net absorbance unit × individual sample dilution factor) [17,18]. Heated Total MDA (releasing both free and protein-bound aldehydes) was designated as the sole primary lipid peroxidation endpoint; room-temperature Free MDA and derived Protein-Bound MDA (max[0, Total MDA − Free MDA]) were segregated as exploratory sub-fractions (S1 Table) to avoid compounded subtraction variance and multiplicity.

Total superoxide dismutase (T-SOD) activity was measured via WST-1 formazan inhibition kinetics (1 U defined as 50% inhibition of superoxide-mediated reduction; U/mL). Catalase (CAT) activity was determined by the ammonium molybdate hydrogen peroxide decomposition method calibrated against run-specific substrate blanks (U/mL) [19]. Glutathione peroxidase (GPx) activity was measured using a colorimetric coupled assay calibrated to each analytical run’s internal GSH standard and blank according to the manufacturer’s instructions, multiplied by each sample’s individual dilution factor. Plasma NFE2L2 (NRF2) and NF-κB (RELA) protein concentrations (ng/mL) were quantified using human sandwich ELISA kits interpolated from plate-specific standard curves and multiplied by individual sample dilution factors.

### Derived redox indices and statistical analysis

Six mechanistic ratios were computed for each specimen: two established enzymatic peroxide-balance ratios – the SOD/Catalase ratio and T-SOD / (CAT + GPx) (operationally labelled here as the Peroxide Load Index, PLI) – together with four exploratory composite ratios capturing pro-oxidant burden, thiol turnover, and transcriptional polarity: the Total MDA (µmol/L) / GSH (µmol/L) oxidative stress ratio, its Log₁₀ transform, the GPx/GSH ratio (U/mL per µmol/L), and the NRF2 / NF-κB ratio. Because plasma redox markers are right-skewed, descriptive distributions are reported as both mean ± standard deviation (SD) and median with interquartile range (IQR), supplemented by non-parametric 5th–95th percentiles for the healthy reference cohort.

Within-subject 0 h to 24 h adaptation among healthy controls in the primary analytic cohort (n = 25–27 complete analyte-specific pairs across both batches) was assessed with two-sided Wilcoxon signed-rank tests (primary) and paired t-tests, accompanied by Mann–Whitney U attrition audits comparing paired controls against 0 h-only and 24 h-only strata. Cross-sectional observational comparisons between asphyxiated neonates and healthy controls used two-sided Mann–Whitney U tests across the primary analytic cohort, verified with tie-corrected batch-stratified van Elteren rank tests (to adjust formally for the asymmetric asphyxia-to-control allocation across Batches 1 and 2), alongside full combined sensitivity tables (S2 Table). Clinical–biochemical coupling was tested with Spearman rank correlation (ρ), Pearson correlation (r), and batch-adjusted partial correlation (controlling for analytical batch where baseline kit-lot offsets existed).

For causal longitudinal inference between randomised NAC and placebo arms, three small-sample estimation methods were aligned with current longitudinal trial guidance [20–26]: (1) Constrained longitudinal data analysis (cLDA) linear mixed-effects models on natural-log-transformed biomarkers, constraining the pre-dose 0 h mean equal across randomised arms as guaranteed by randomisation and estimating pooled post-baseline Geometric Mean Ratios (GMR = exp[β_NAC], with 95% CIs) using restricted maximum likelihood (REML) with Kenward–Roger small-sample degrees of freedom [20–23]. To separate on-treatment pharmacology from post-dosing durability, cLDA models were fitted separately across the 24–72 h Active On-Treatment Window (complete N = 10, covering all six infusions with no flagged haemolysis) and the full 24–120 h Post-Baseline and Washout Window (ITT n = 9 at 120 h, plus non-lysed sensitivity subset n = 8 excluding the single visibly haemolysed placebo specimen); (2) Interval change scores (Δ24 h → 72 h and Δ24 h → 120 h) and time-weighted trapezoidal areas under the curve (AUC) evaluated via Welch t-based 95% CIs, exact two-sided permutation tests across every possible treatment allocation (252 permutations for 5 vs. 5; 126 for 4 vs. 5; 70 for 4 vs. 4; 35 for 3 vs. 4) [24], exact Mann–Whitney U tests, and Bayesian posterior probabilities of benefit P(benefit | data) under a weakly informative neutral prior [25]; and (3) Healthy-cohort benchmarking quantifying the proportion of asphyxiated neonates in each arm falling within the healthy 24 h 5th–95th percentile band by 120 h. In accordance with CONSORT 2025 for early-closed Seed cohorts (S1 Checklist), all p-values are two-sided, nominal, and unadjusted for multiplicity, and interpretation focuses on effect estimates and uncertainty intervals [26].

Descriptive summaries, non-parametric tests (Mann–Whitney U, Wilcoxon signed-rank), and bivariate correlations were executed in IBM SPSS Statistics version 31.0 (IBM Corp., Armonk, NY, USA). Constrained longitudinal mixed-effects models with Kenward–Roger degrees of freedom (lme4 v2.1-0, lmerTest v3.2-1, pbkrtest v0.5.5), exact two-sided permutation tests, Bayesian posterior probabilities, and 120 h reference-band convergence checks were executed in R version 4.6.1 (R Foundation for Statistical Computing, Vienna, Austria). Full verification syntax and timestamped output logs are archived alongside the de-identified datasets.

## Results

### Cohort characteristics and sampling completeness

Baseline maternal and neonatal characteristics comparing the 51 non-randomised healthy reference newborns and the 10 randomised asphyxiated neonates are detailed in Table 1, and cohort enrolment, pre-unblinding biorepository auditing, randomisation, and serial specimen flow are summarised in Fig 1. The asphyxiated neonates had slightly greater estimated gestational age (median 39.5 vs. 38.0 weeks, p = 0.0208), and as expected from the clinical case definition, they had markedly lower 5-minute Apgar scores (median 5.0 vs. 8.0, p < 0.0001). Birth weight (p = 0.2185), maternal age (p = 0.9144), and point-of-care screening G6PD activity (median 9.45 vs. 10.90 U/g Hb, p = 0.0549) did not differ significantly between cohorts. Forty-six of the 49 non-lysed healthy controls contributed undiluted measurements to primary normative distributions across at least one assay panel (only three controls, each with a single sampled timepoint, required 1:10 dilution across all seven analytes and contributed no undiluted data). Within this primary reference cohort, attrition audits confirmed no baseline selection bias between paired controls and 0 h-only controls (all baseline Mann–Whitney U p ≥ 0.1689) or 24 h-only controls (all 24 h Mann–Whitney U p ≥ 0.2813).

**Fig 1.**
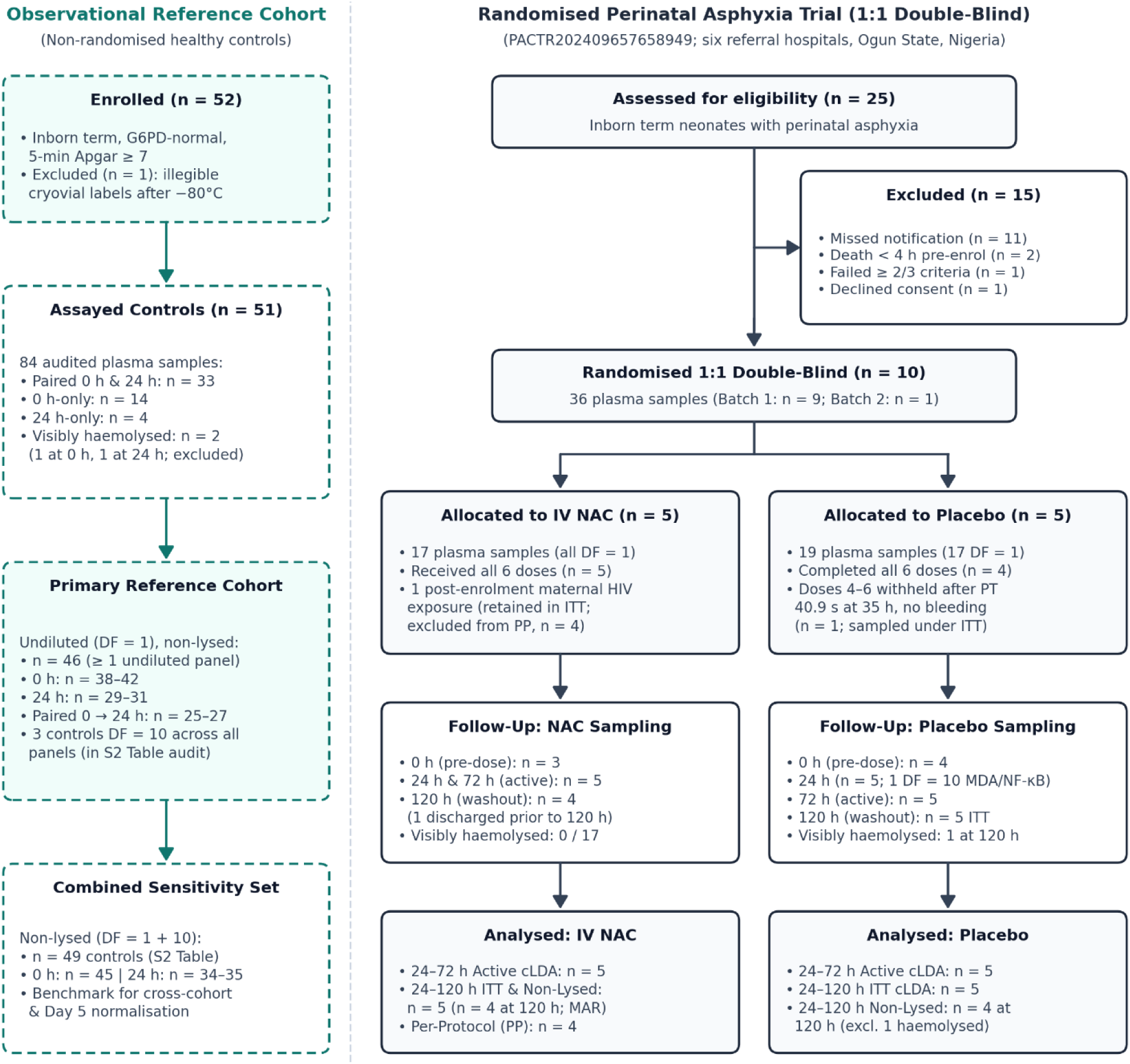
CONSORT 2025 biochemical cohort and specimen flow diagram. Participant enrolment, pre-unblinding plate quality control (149 raw bench rows audited to 120 unique quality-controlled plasma specimens across 61 neonates), separation of the non-randomised healthy term reference stratum (N = 51 assayed; N = 46 contributing primary undiluted DF = 1 benchmarks) from the double-blind 1:1 randomised perinatal asphyxia trial stratum (N = 10; 5 intravenous NAC vs. 5 saline placebo), serial specimen availability (0 h, 24 h, 72 h, and 120 h), and longitudinal analysis sets across six referral hospitals in Ogun State, Nigeria (PACTR202409657658949).

**Table 1.**
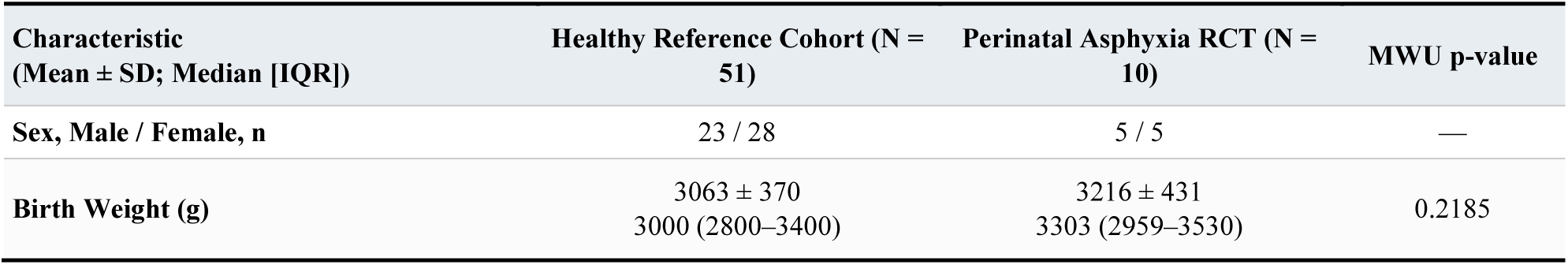
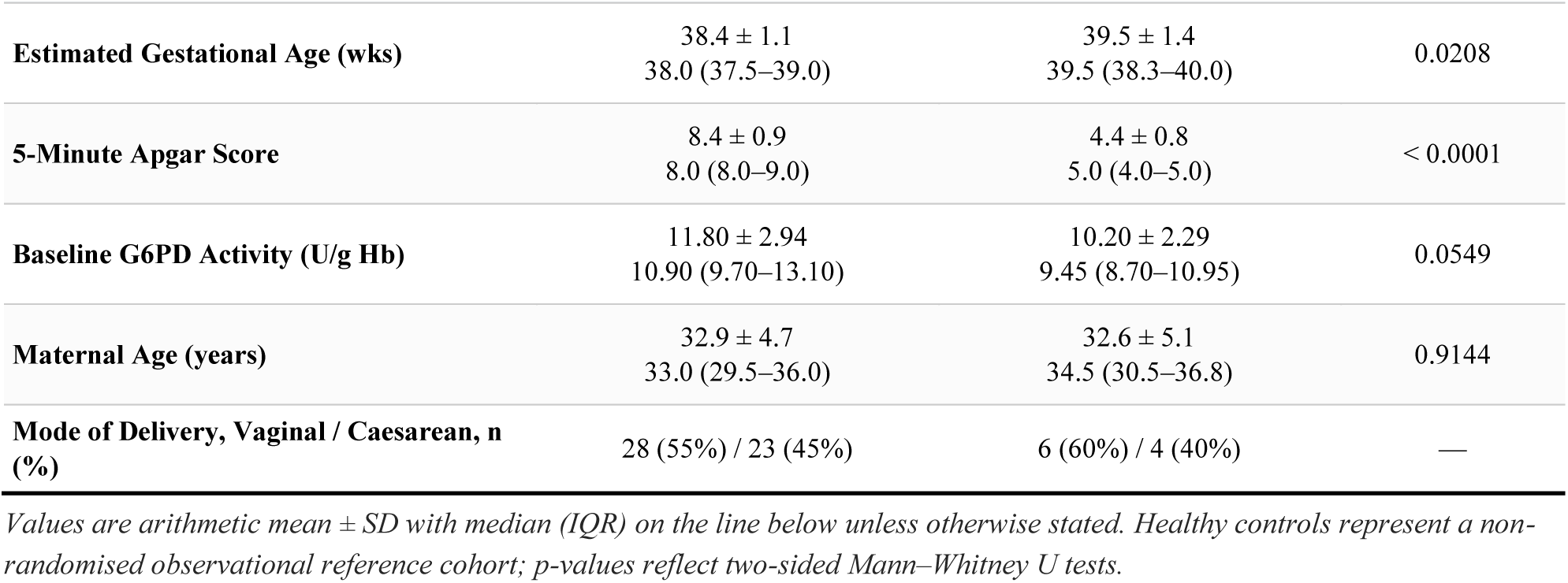
Baseline demographic and clinical characteristics of the observational healthy term reference cohort and the randomised perinatal asphyxia cohort.

### Normative plasma redox distributions and 0 h to 24 h extrauterine adaptation

Table 2 summarises birth (0 h) and 24-hour postnatal plasma redox distributions across the primary healthy term reference cohort (n = 38–42 at 0 h; n = 29–31 at 24 h; n = 25–27 complete pairs). Concentrations of reduced GSH (median 18.83 to 12.28 mg/L [61.27 to 39.96 µmol/L], Wilcoxon p = 0.2192), Total MDA (median 3.83 to 3.95 µmol/L, p = 0.0696), T-SOD (median 551.20 to 537.07 U/mL, p = 0.1286), catalase (median 79.46 to 121.71 U/mL, p = 0.9153), GPx (median 20.51 to 20.32 U/mL, p = 0.9906), NF-κB (median 2.27 to 2.41 ng/mL, p = 0.7712), and all derived redox ratios remained stable over the first 24 hours of extrauterine life. Plasma NFE2L2 (NRF2) showed a modest directional rise across 0 h to 24 h (median 0.76 to 0.97 ng/mL; mean 0.77 to 1.06 ng/mL; paired Wilcoxon p = 0.0954), consistent with early postnatal antioxidant priming upon transition to room air. Exploratory reference distributions for room-temperature Free MDA and derived Protein-Bound MDA are presented in S1 Table, and full combined sensitivity intervals including 1:10 diluted Batch 2 specimens are shown in S2 Table.

**Table 2.** Plasma redox distributions at birth (0 h) and 24 h in undiluted (DF = 1), non-lysed healthy term Nigerian neonates.

| **Biomarker / Redox Index** | **0h n** | **0h Mean ± SD** | **0h Median (IQR)** | **0h 5th–95th** | **24h n** | **24h Mean ± SD** | **24h Median (IQR)** | **24h 5th–95th** | **Paired Wilc p** |
|---|---|---|---|---|---|---|---|---|---|
| **Reduced GSH (mg/L)** | 42 | 29.21 ± 36.74 | 18.83 (3.27–42.98) | 1.16–73.28 | 31 | 17.72 ± 17.89 | 12.28 (4.09–25.17) | 1.16–55.47 | 0.2246 |
| **Reduced GSH (μmol/L, SI)** | 42 | 95.05 ± 119.53 | 61.27 (10.64–139.85) | 3.77–238.45 | 31 | 57.67 ± 58.20 | 39.96 (13.31–81.92) | 3.77–180.48 | 0.2192 |
| **Total MDA (μmol/L)** | 38 | 3.53 ± 1.65 | 3.83 (2.30–4.33) | 0.78–6.26 | 29 | 4.01 ± 1.77 | 3.95 (2.85–4.58) | 1.29–7.21 | 0.0696 |
| **T-SOD Activity (U/mL)** | 41 | 516.99 ± 126.25 | 551.20 (438.13–603.02) | 330.72–652.49 | 31 | 512.89 ± 82.64 | 537.07 (500.55–561.80) | 351.92–585.36 | 0.1286 |
| **Catalase Activity (U/mL)** | 42 | 104.72 ± 80.66 | 79.46 (32.39–175.58) | 13.62–236.55 | 31 | 121.35 ± 91.12 | 121.71 (41.80–181.43) | 5.51–268.61 | 0.9153 |
| **GPx Activity (U/mL)** | 41 | 20.93 ± 7.81 | 20.51 (16.33–25.76) | 12.07–35.88 | 31 | 21.30 ± 9.57 | 20.32 (14.66–26.34) | 8.97–38.64 | 0.9906 |
| **NFE2L2 / NRF2 (ng/mL)** | 41 | 0.77 ± 0.44 | 0.76 (0.40–1.04) | 0.10–1.45 | 31 | 1.06 ± 0.70 | 0.97 (0.58–1.41) | 0.18–2.28 | 0.0954 |
| **NF-κB / RELA (ng/mL)** | 38 | 2.62 ± 2.70 | 2.27 (0.97–2.54) | 0.45–6.74 | 29 | 3.17 ± 3.02 | 2.41 (1.54–3.66) | 0.31–8.90 | 0.7712 |
| **Total MDA / GSH Ratio (μM/μM)** | 38 | 0.25 ± 0.34 | 0.08 (0.03–0.32) | 0.01–1.05 | 29 | 0.34 ± 0.48 | 0.13 (0.05–0.42) | 0.01–1.36 | 0.5424 |
| **Log<sub>10</sub>(Total MDA / GSH)** | 38 | -1.09 ± 0.77 | -1.10 (-1.58–-0.49) | -2.26–0.02 | 29 | -0.89 ± 0.65 | -0.90 (-1.34–-0.38) | -1.88–0.13 | 0.2099 |
| **SOD / Catalase Ratio** | 41 | 77.90 ± 430.38 | 4.51 (3.23–13.43) | 2.44–37.36 | 31 | 88.75 ± 423.69 | 4.66 (3.11–10.88) | 2.11–99.54 | 0.9341 |
| **Peroxide Load Index [SOD/(Cat+GPx)]** | 41 | 6.74 ± 5.79 | 3.69 (2.81–9.00) | 2.27–19.65 | 31 | 7.18 ± 8.94 | 4.22 (2.68–7.11) | 1.89–23.26 | 0.9341 |
| **GPx / GSH Ratio (U/mL per μM)** | 41 | 1.41 ± 2.05 | 0.34 (0.11–1.90) | 0.07–6.07 | 31 | 1.50 ± 2.10 | 0.56 (0.23–1.32) | 0.09–6.71 | 0.5619 |
| **NRF2 / NF-κB Ratio** | 38 | 0.74 ± 1.81 | 0.40 (0.16–0.70) | 0.06–1.20 | 29 | 1.46 ± 3.26 | 0.40 (0.17–0.63) | 0.05–8.13 | 0.3810 |

*Reflects undiluted (DF = 1), non-lysed healthy term controls across Batches 1 and 2 (excluding two visibly haemolysed controls and analyte-specific 1:10 diluted Batch 2 assays; n = 25–27 complete paired specimens for two-sided Wilcoxon signed-rank tests). Exploratory Free MDA and Protein-Bound MDA intervals appear in S1 Table; combined DF = 1 and DF = 10 sensitivity intervals appear in S2 Table.*

### Acute redox-inflammatory signatures of perinatal asphyxia and clinical-biochemical coupling

Comparing asphyxiated neonates against healthy term controls across the primary analytic cohort confirmed two acute pathophysiological signatures coupled directly to clinical depression and perinatal acidaemia (Table 3, Fig 2). At birth (0 h), asphyxiated neonates displayed significantly higher plasma NF-κB (RELA) (n = 45 [7 vs. 38]: median 4.02 vs. 2.27 ng/mL, mean 6.12 vs. 2.62 ng/mL, Mann–Whitney U p = 0.0434; batch-stratified van Elteren p = 0.0268). By 24 hours, whereas healthy controls down-regulated plasma T-SOD, asphyxiated neonates maintained significantly elevated T-SOD activity (n = 41 [10 vs. 31]: median 606.56 vs. 537.07 U/mL, mean 576.40 vs. 512.89 U/mL, Mann–Whitney U p = 0.0043; Welch t p = 0.0400; van Elteren p = 0.0031).

**Table 3.** Acute perinatal asphyxia redox-inflammatory perturbations and clinical–biochemical coupling correlations.

| **Comparison / Correlation Pair** | **Cohort & Timepoint** | **n** | **Primary Statistic (p-value)** | **Secondary / Sensitivity Check** | **Pathophysiological Interpretation** |
|---|---|---|---|---|---|
| **Asphyxia vs. Control → NF-κB (RELA)** | All Neonates, 0 h | 45 (7 vs 38) | Med 4.02 vs 2.27 ng/mL (MWU p = 0.0434) | van Elteren p = 0.0268;<br>Mean 6.12 vs 2.62 ng/mL | Birth pro-inflammatory NF-κB surge in asphyxia |
| **Asphyxia vs. Control → T-SOD Activity** | All Neonates, 24 h | 41 (10 vs 31) | Med 606.56 vs 537.07 U/mL (MWU p = 0.0043) | Welch t p = 0.0400;<br>van Elteren p = 0.0031 | Persistent 24 h superoxide dismutation stress |
| **5-Min Apgar Score vs. 24 h T-SOD** | All Neonates, 24 h | 41 | Batch-adj. partial r = −0.421 (p = 0.0068) | Rank partial ρ = −0.437 (p = 0.0048);<br>Unadj. ρ = −0.284 (p = 0.0722) | Severe birth depression drives 24 h SOD demand |
| **Cord Lactate vs. 24 h Total MDA** | Asphyxiated (ITT), 24 h | 10 | ρ = +0.673 (p = 0.0330) | r = +0.715 (p = 0.0200);<br>Undiluted (n = 9)†: ρ = +0.550 (p = 0.1250) | Admission lactic acidosis predicts 24 h lipid peroxidation |
| **Cord pH vs. 24 h Reduced GSH** | Asphyxiated, 24 h | 10 | ρ = +0.584 (p = 0.0765) | r = +0.691 (p = 0.0268) | More severe acidaemia depletes 24 h glutathione pools |
| **Cord pH / Apgar vs. 24 h NRF2** | Asphyxiated, 24 h | 10 | pH ρ = −0.772 (p = 0.0089) | Apgar ρ = −0.676 (p = 0.0317) | Endogenous NRF2 response scales with hypoxic insult |
| **Baseline G6PD vs. 0 h GPx/GSH Ratio** | All Neonates, 0 h | 48 | Pearson r = +0.407 (p = 0.0041) | Spearman ρ = +0.248 (p = 0.0895) | NADPH supply supports thiol cycling at birth |
| **T-SOD vs. Catalase Enzymatic Triad** | Healthy Controls, 0 h & 24 h | 41 / 31 | 0 h ρ = +0.543 (p = 0.0002) | 24 h ρ = +0.583 (p = 0.0006) | Tight SOD–Catalase coupling prevents H<sub>2</sub>O<sub>2</sub> build-up |
| **24 h GPx vs. 24 h Free MDA\*** | Asphyxiated (ITT), 24 h | 10 | ρ = −0.784 (p = 0.0072) | r = −0.771 (p = 0.0090);<br>Undiluted (n = 9)†: ρ = −0.862 (p = 0.0028) | Higher 24 h GPx activity actively clears unbound aldehydes |

*Primary cross-cohort analyses reflect undiluted (DF = 1), non-lysed specimens across both analytical runs using two-sided Mann–Whitney U, tie-corrected batch-stratified van Elteren rank tests, and batch-adjusted partial correlation; intra-batch Batch 1 checks and combined (DF = 1 and DF = 10) sensitivity checks appear in S2 Table. \*Exploratory Free MDA sub-fraction. †Sensitivity excluding the single non-lysed 24 h placebo specimen assayed at 1:10 dilution for MDA.*

**Fig 2.**
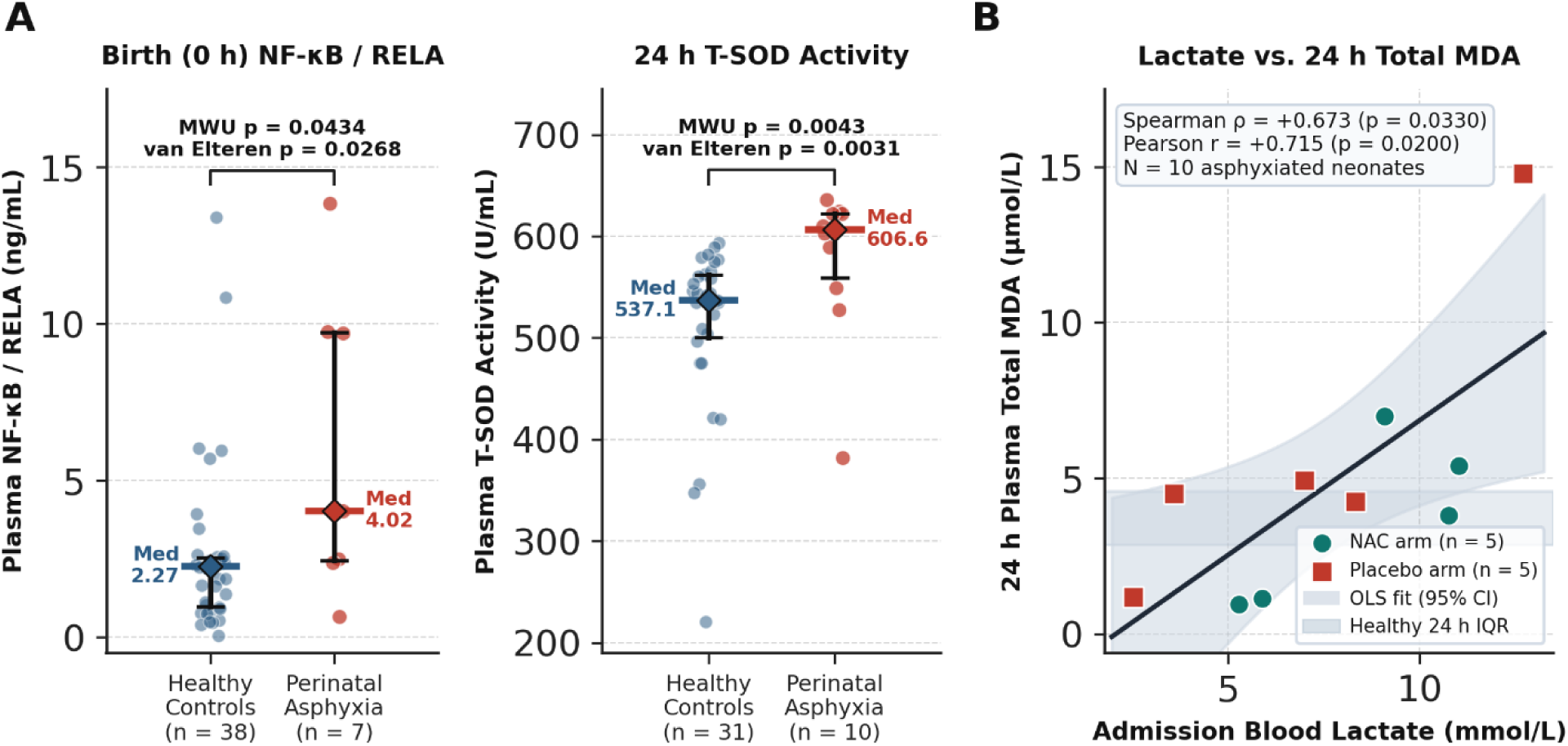
Acute redox-inflammatory signatures of perinatal asphyxia and metabolic–peroxidative coupling. (A) Individual plasma distributions with medians (diamonds) and interquartile ranges across the full undiluted cohort comparing healthy term controls and asphyxiated neonates, illustrating elevated birth (0 h) plasma NF-κB/RELA (median 4.02 vs. 2.27 ng/mL; mean 6.12 ± 4.95 vs. 2.62 ± 2.70 ng/mL; Mann–Whitney U p = 0.0434, van Elteren p = 0.0268) and persistent 24 h T-SOD elevation (median 606.6 vs. 537.1 U/mL; mean 576.4 ± 76.8 vs. 512.9 ± 82.6 U/mL; Mann–Whitney U p = 0.0043, van Elteren p = 0.0031). (B) Positive coupling between admission blood lactate and 24 h plasma Total MDA across all 10 randomised asphyxiated neonates (Spearman ρ = +0.673, p = 0.0330; Pearson r = +0.715, p = 0.0200), overlaid with the OLS regression line (95% CI) and undiluted healthy 24 h IQR (2.85–4.58 µmol/L).

Lower 5-minute Apgar scores predicted higher 24-hour T-SOD activity after adjusting for analytical batch (n = 41: batch-adjusted partial r = −0.421, p = 0.0068; batch-adjusted rank partial ρ = −0.437, p = 0.0048; unadjusted ρ = −0.284, p = 0.0722). Within the 10 randomised asphyxiated neonates, higher admission blood lactate closely predicted 24-hour plasma Total MDA (ρ = +0.673, p = 0.0330; r = +0.715, p = 0.0200; Fig 2B; sensitivity excluding the single 24 h 1:10 diluted placebo specimen, n = 9: ρ = +0.550, p = 0.1250, S2 Table). Deeper cord acidaemia (lower blood pH) correlated with lower 24-hour plasma GSH reserves (ρ = +0.584, p = 0.0765; r = +0.691, p = 0.0268) and stronger compensatory 24-hour NRF2 mobilisation (ρ = −0.772, p = 0.0089; 5-minute Apgar vs. 24 h NRF2 ρ = −0.676, p = 0.0317). Higher screening G6PD activity correlated positively with the 0 h GPx/GSH ratio across the full cohort (n = 48: r = +0.407, p = 0.0041; Spearman ρ = +0.248, p = 0.0895). Among healthy controls, T-SOD and catalase exhibited tight enzymatic coupling at both 0 h (n = 41, ρ = +0.543, p = 0.0002) and 24 h (n = 31, ρ = +0.583, p = 0.0006), while among asphyxiated neonates higher 24-hour GPx activity correlated inversely with exploratory 24-hour Free MDA (n = 10: ρ = −0.784, p = 0.0072; undiluted n = 9: ρ = −0.862, p = 0.0028).

### Longitudinal redox and inflammatory responses to intravenous NAC: 24–72 h active dosing versus 24–120 h post-baseline window

Serial 0 h to 120 h plasma redox trajectories by treatment arm are summarised in Table 4, while constrained longitudinal models (REML cLDA with Kenward–Roger degrees of freedom), interval change scores, time-weighted AUCs, exact permutation tests, Bayesian posterior probabilities, and 120 h reference-band convergence are presented in Tables 5 and 6 and illustrated in Fig 3. Evaluating both the 24–72 h Active On-Treatment Window (complete N = 10, covering all six 12-hourly infusions with no flagged haemolysis) and the full 24–120 h Post-Baseline and Washout Window (ITT n = 9 at 120 h; non-lysed sensitivity subset n = 8 excluding the single visibly haemolysed placebo specimen) revealed two distinct biological phases.

**Fig 3.**
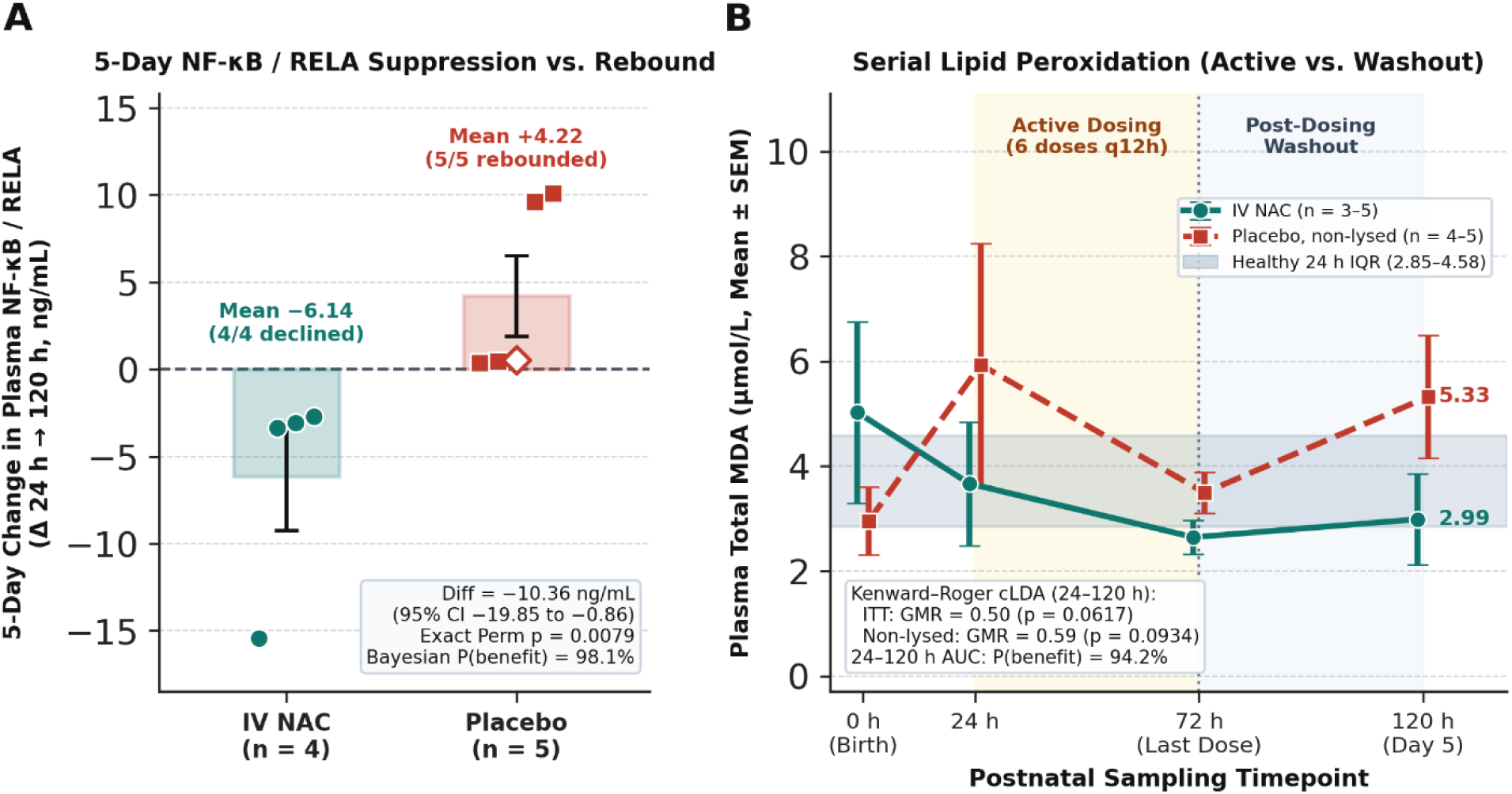
Dual-window modulation of plasma NF-κB inflammation and lipid peroxidation by intravenous N-acetylcysteine. (A) Five-day plasma NF-κB/RELA change (Δ 24 h → 120 h; ITT n = 9) showing universal suppression across paired NAC neonates (4/4 declined, mean −6.14 ng/mL) versus universal rebound in paired placebo neonates (5/5 increased, mean +4.22 ng/mL; open diamond denotes the single visibly haemolysed Day 5 placebo specimen; difference −10.36 ng/mL, 95% CI −19.85 to −0.86; exact permutation p = 0.0079; Bayesian P[benefit] = 98.1%). (B) Serial plasma Total MDA (mean ± SEM; non-lysed placebo trajectory shown) across the Active Dosing Window (24–72 h, N = 10, no flagged haemolysis; Kenward–Roger cLDA GMR = 0.68, p = 0.2340) and Post-Dosing Washout Window (72–120 h; full 24–120 h non-lysed cLDA GMR = 0.59, p = 0.0934; ITT GMR = 0.50, p = 0.0617; 24–120 h AUC P[benefit] = 94.2%), showing sustained NAC containment within the healthy 24 h IQR (2.85–4.58 µmol/L, shaded band).

**Table 4.** Longitudinal plasma redox and transcriptional biomarker trajectories from 0 h to 120 h in randomised asphyxiated neonates (values are mean ± SD [median]).

| **Biomarker (Unit)** | **Arm** | **0 h<br>(NAC n = 3;<br>Pla n = 4)** | **24 h<br>(NAC n = 5;<br>Pla n = 5)** | **72 h<br>(NAC n = 5;<br>Pla n = 5)** | **120 h ITT<br>(NAC n = 4;<br>Pla n = 5)** | **120 h Sensitivity†<br>(Placebo n = 4)** |
|---|---|---|---|---|---|---|
| **Reduced GSH<br>(µmol/L)** | **NAC** | 151.84 ± 191.48<br>(42.62) | 76.19 ± 96.70<br>(42.62) | 100.92 ± 122.90<br>(31.97) | 28.92 ± 44.75<br>(8.00) | *Same as ITT* |
|  | Placebo | 67.71 ± 53.17<br>(66.60) | 71.30 ± 71.21<br>(58.61) | 103.62 ± 67.39<br>(133.19) | 123.87 ± 97.11*<br>(74.59) | 89.91 ± 69.89<br>(66.60) |
| **Total MDA<br>(µmol/L)** | **NAC** | 5.02 ± 2.99<br>(3.39) | 3.67 ± 2.64<br>(3.82) | 2.65 ± 0.72<br>(2.81) | 2.99 ± 1.74<br>(3.61) | *Same as ITT* |
|  | Placebo | 2.96 ± 1.30<br>(3.40) | 5.93 ± 5.16<br>(4.51) | 3.50 ± 0.87<br>(3.14) | 16.67 ± 25.44*<br>(4.89) | 5.33 ± 2.35<br>(4.48) |
| **T-SOD<br>(U/mL)** | **NAC** | 612.44 ± 30.07<br>(605.38) | 582.29 ± 43.23<br>(588.89) | 606.32 ± 36.25<br>(603.02) | 584.77 ± 21.27<br>(581.83) | *Same as ITT* |
|  | Placebo | 522.93 ± 126.12<br>(572.40) | 570.52 ± 106.35<br>(610.09) | 561.94 ± 79.99<br>(595.96) | 1261.16 ± 1429.67*<br>(664.27) | 622.46 ± 74.99<br>(648.95) |
| **Catalase<br>(U/mL)** | **NAC** | 104.06 ± 76.38<br>(61.10) | 177.61 ± 82.25<br>(189.80) | 161.27 ± 109.95<br>(237.09) | 137.35 ± 28.17<br>(131.06) | *Same as ITT* |
|  | Placebo | 131.30 ± 74.24<br>(127.73) | 119.42 ± 81.79<br>(140.40) | 149.00 ± 101.47<br>(178.59) | 108.65 ± 79.76*<br>(112.78) | 105.59 ± 91.76<br>(89.38) |
| **GPx<br>(U/mL)** | **NAC** | 21.08 ± 9.58<br>(25.30) | 21.71 ± 10.24<br>(18.86) | 14.72 ± 9.10<br>(16.79) | 25.13 ± 15.80<br>(19.90) | *Same as ITT* |
|  | Placebo | 18.14 ± 13.29<br>(16.68) | 24.40 ± 5.57<br>(24.38) | 19.63 ± 5.33<br>(17.94) | 36.98 ± 43.66*<br>(18.63) | 17.48 ± 2.39<br>(17.71) |
| **NFE2L2 / NRF2<br>(ng/mL)** | **NAC** | 1.02 ± 1.04<br>(0.74) | 0.77 ± 0.19<br>(0.72) | 1.44 ± 0.89<br>(1.44) | 1.06 ± 0.85<br>(0.97) | *Same as ITT* |
|  | Placebo | 1.11 ± 0.22<br>(1.06) | 1.01 ± 0.33<br>(0.85) | 1.37 ± 1.60<br>(0.97) | 2.11 ± 2.16*<br>(1.09) | 1.18 ± 0.73<br>(1.03) |
| **NF-κB / RELA<br>(ng/mL)** | **NAC** | 4.87 ± 4.22<br>(2.49) | 8.46 ± 5.95<br>(8.59) | 6.00 ± 7.32<br>(2.82) | 3.82 ± 2.28<br>(4.04) | *Same as ITT* |
|  | Placebo | 7.06 ± 5.86<br>(6.87) | 1.85 ± 1.30<br>(1.27) | 2.46 ± 1.03<br>(2.11) | 6.07 ± 5.72*<br>(2.40) | 7.13 ± 6.00<br>(6.60) |
| **NRF2 / NF-κB<br>Ratio** | **NAC** | 0.40 ± 0.43<br>(0.31) | 0.16 ± 0.15<br>(0.08) | 0.58 ± 0.42<br>(0.54) | 0.39 ± 0.33<br>(0.36) | *Same as ITT* |
|  | Placebo | 0.46 ± 0.60<br>(0.18) | 0.67 ± 0.30<br>(0.65) | 0.52 ± 0.40<br>(0.46) | 1.02 ± 1.33*<br>(0.46) | 0.47 ± 0.59<br>(0.26) |

*Values are arithmetic mean ± SD with median in parentheses on the line below. To convert reduced GSH from µmol/L to mg/L, divide by 3.254. \*Placebo 120 h ITT (n = 5) includes one visibly haemolysed specimen. †Sensitivity column excludes that single visibly haemolysed placebo specimen (n = 4); all four NAC 120 h specimens had no flagged haemolysis.*

**Table 5.** Constrained longitudinal data analysis (cLDA) Geometric Mean Ratios (NAC / placebo) with Kenward–Roger small-sample degrees of freedom across 24–72 h and 24–120 h windows, and 120 h healthy reference-band convergence.

| **Biomarker (log-scale cLDA)** | **24–72 h Active Window<br>GMR (95% CI), df, p_KR<br>[N = 10]** | **24–120 h Full ITT<br>GMR (95% CI), df, p_KR<br>[n = 9 at 120 h]** | **24–120 h Non-Lysed<br>GMR (95% CI), df, p_KR<br>[n = 8 at 120 h]** | **120 h Within Healthy 24 h 5th–95th Band<br>(NAC vs. Placebo)** |
|---|---|---|---|---|
| **Reduced GSH (µmol/L)** | 0.74 (0.15–3.73)<br>df = 17.2, p = 0.7018 | 0.46 (0.13–1.69)<br>df = 12.7, p = 0.2206 | 0.54 (0.16–1.88)<br>df = 11.7, p = 0.3041 | 4/4 (100%) vs. 3/5 (60%) |
| **Total MDA (µmol/L)** | 0.68 (0.35–1.32)<br>df = 13.9, p = 0.2340 | 0.50 (0.24–1.04)<br>df = 13.0, p = 0.0617 | 0.59 (0.31–1.11)<br>df = 13.4, p = 0.0934 | 3/4 (75%) vs. 3/5 (60%) |
| **T-SOD (U/mL)** | 0.95 (0.85–1.06)<br>df = 19.2, p = 0.3491 | 0.92 (0.68–1.23)<br>df = 11.9, p = 0.5236 | 0.94 (0.84–1.06)<br>df = 29.2, p = 0.3183 | 2/4 (50%) vs. 1/5 (20%) |
| **Catalase (U/mL)** | 1.55 (0.45–5.33)<br>df = 20.8, p = 0.4692 | 1.55 (0.56–4.28)<br>df = 15.1, p = 0.3727 | 1.75 (0.59–5.21)<br>df = 18.9, p = 0.2981 | 4/4 (100%) vs. 5/5 (100%) |
| **GPx (U/mL)** | 0.69 (0.36–1.31)<br>df = 13.9, p = 0.2337 | 0.74 (0.42–1.29)<br>df = 11.9, p = 0.2576 | 0.82 (0.49–1.38)<br>df = 11.7, p = 0.4188 | 3/4 (75%) vs. 4/5 (80%) |
| **NFE2L2 / NRF2 (ng/mL)** | 1.05 (0.48–2.28)<br>df = 13.9, p = 0.8969 | 0.83 (0.40–1.71)<br>df = 11.9, p = 0.5801 | 0.96 (0.46–1.99)<br>df = 12.7, p = 0.8945 | 3/4 (75%) vs. 4/5 (80%) |
| **NF-κB / RELA (ng/mL)** | 2.61 (1.06–6.45)<br>df = 13.9, p = 0.0391* | 1.82 (0.81–4.11)<br>df = 12.7, p = 0.1336 | 1.77 (0.78–4.00)<br>df = 12.0, p = 0.1543 | 4/4 (100%) vs. 3/5 (60%) |
| **NRF2 / NF-κB Ratio** | 0.40 (0.11–1.48)<br>df = 13.9, p = 0.1561 | 0.46 (0.14–1.54)<br>df = 12.4, p = 0.1887 | 0.53 (0.17–1.70)<br>df = 11.7, p = 0.2570 | — |

*Fitted via REML in R v4.6.1 (lme4, lmerTest, pbkrtest) constraining pre-dose 0 h means equal across randomised arms. GMR < 1.0 favours NAC for Total MDA, T-SOD, and NF-κB; GMR > 1.0 favours NAC for GSH, catalase, GPx, NRF2, and NRF2/NF-κB ratio. \*24–72 h NF-κB level GMR reflects higher 24 h starting NF-κB in NAC prior to complete 24 h → 120 h suppression (Table 6). Rightmost column benchmarks Day 5 values against undiluted (DF = 1) healthy 24 h 5th–95th percentile intervals (Table 2). Sensitivity estimates excluding the single non-lysed 24 h 1:10 diluted placebo specimen appear in S2 Table. All p-values are two-sided, nominal, and unadjusted.*

**Table 6.** Longitudinal biomarker change scores and time-weighted AUC: effect estimates, 95% confidence intervals, exact permutation tests, and Bayesian posterior probabilities.

| **Biomarker Endpoint** | **NAC Mean** | **Placebo Mean** | **Mean Difference (95% CI)** | **Nominal Exact Perm / MWU p** | **Bayesian P(Benefit)** |
|---|---|---|---|---|---|
| **Δ NF-κB / RELA (24h → 120h, ITT n = 4 vs 5)** | −6.14 (4/4 ↓) | +4.22 (5/5 ↑) | −10.36 (−19.85 to −0.86) | Perm p = 0.0079<br>MWU p = 0.0159 | **98.1%** |
| **Δ NF-κB / RELA (24h → 120h, NL n = 4 vs 4)** | −6.14 (4/4 ↓) | +5.14 (4/4 ↑) | −11.27 (−21.42 to −1.13) | Perm p = 0.0286<br>MWU p = 0.0286 | **98.3%** |
| **Δ NF-κB / RELA (24h → 72h, Active N=10)** | −2.46 | +0.61 | −3.07 (−18.20 to +12.06) | Perm p = 0.6111<br>MWU p = 0.4206 | 69.6% |
| **Δ NRF2 / NF-κB Ratio (24h → 72h, Active N=10)** | +0.42 | −0.16 | +0.58 (−0.11 to +1.27) | Perm p = 0.0794<br>Welch t p = 0.0877 | 95.6% |
| **Δ Total MDA (0h → 24h, Early, n=3 vs 4)** | −1.99 (3/3 ↓) | +3.22 | −5.21 (−16.54 to +6.12) | Perm p = 0.2857<br>MWU p = 0.2286 | 88.0% |
| **Δ Total MDA (24h → 120h, NL n = 4 vs 4)** | +0.15 | +1.60 | −1.45 (−4.55 to +1.65) | Perm p = 0.2286<br>MWU p = 0.2000 | 85.3% |
| **Total MDA Time-Wtd AUC (24–120h, NL)** | 2.74 μM | 4.09 μM | −1.36 (−3.18 to +0.47) | Perm p = 0.0857<br>MWU p = 0.1143 | **94.2%** |
| **Δ Reduced GSH (24h → 72h, PP Active n=4 vs 5)** | +27.10 (3.6×) | +9.93 | +17.17 (−44.26 to +78.59) | Perm p = 0.4683<br>MWU p = 0.7302 | 75.8% |

*All p-values are two-sided, nominal, and unadjusted. Exact permutation tests evaluate every possible treatment allocation (252 for 5 vs. 5; 126 for 4 vs. 5; 70 for 4 vs. 4; 35 for 3 vs. 4). Bayesian P(benefit) denotes the posterior probability of a favourable NAC effect under a weakly informative neutral prior. NL = non-lysed 120 h sensitivity subset (excluding the one haemolysed sample).*

Active on-treatment window (24–72 h, N = 10): During active NAC dosing, Per-Protocol plasma GSH mounted a 3.6-fold rise from its 24 h nadir (10.44 to 37.54 mg/L [33.97 to 122.16 µmol/L]; Δ = +27.10 vs. +9.93 mg/L in placebo; mean difference +17.17 mg/L, 95% CI −44.26 to +78.59; exact permutation p = 0.4683; Bayesian P[benefit] = 75.8%). Over the same 24–72 h period, the NRF2/NF-κB transcriptional ratio shifted upward toward cytoprotective NRF2 dominance in NAC (Δ = +0.42) while declining in placebo (Δ = −0.16; mean difference +0.58, 95% CI −0.11 to +1.27; exact permutation p = 0.0794; Bayesian P[benefit] = 95.6%). On log-scale Kenward–Roger cLDA over 24–72 h (Table 5), Total MDA was lower in NAC (GMR 0.68, 95% CI 0.35–1.32, df = 13.9, p = 0.2340) and catalase higher (GMR 1.55, 95% CI 0.45–5.33, p = 0.4692). Pooled 24–72 h NF-κB level GMR was elevated in NAC (GMR 2.61, 95% CI 1.06–6.45, df = 13.9, p = 0.0391), reflecting higher starting 24 h NF-κB concentrations in the NAC group (mean 8.46 vs. 1.85 ng/mL) before progressive clearance.

Full post-baseline and washout durability window (24–120 h): Extending sampling 48 hours beyond the final infusion exposed sharp divergence between durable NAC containment and late inflammatory and peroxidative rebound in placebo (Fig 3, Tables 5 and 6). Between 24 h and 120 h, plasma NF-κB declined in 100% (4/4) of paired NAC neonates (mean −6.14 ng/mL) while rebounding in 100% (5/5) of paired placebo neonates (mean +4.22 ng/mL ITT; +5.14 ng/mL non-lysed). This produced an ITT difference of −10.36 ng/mL (95% CI −19.85 to −0.86; exact permutation p = 0.0079; exact Mann–Whitney U p = 0.0159; Bayesian P[benefit] = 98.1%) and a non-lysed sensitivity difference of −11.27 ng/mL (95% CI −21.42 to −1.13; exact permutation p = 0.0286; exact Mann–Whitney U p = 0.0286; Bayesian P[benefit] = 98.3%).

Concurrently, Total MDA in the NAC arm declined from 5.02 µmol/L at 0 h to 3.67 µmol/L at 24 h and 2.65 µmol/L at 72 h, remaining flat at 2.99 µmol/L at 120 h inside the healthy 24 h IQR (2.85–4.58 µmol/L), whereas non-lysed placebo Total MDA rebounded from 3.50 µmol/L at 72 h to 5.33 µmol/L at 120 h (ITT 16.67 µmol/L including the single visibly haemolysed specimen). Under Kenward–Roger cLDA across 24–120 h (Table 5), geometric mean Total MDA was 50% lower in NAC in ITT (GMR 0.50, 95% CI 0.24–1.04, df = 13.0, p = 0.0617) and 41% lower in the non-lysed sensitivity set (GMR 0.59, 95% CI 0.31–1.11, df = 13.4, p = 0.0934; excluding the single 24 h 1:10 diluted placebo specimen yielded closely comparable directional estimates, GMR 0.63, df = 17.2, p = 0.1692, S2 Table). Correspondingly, non-lysed 24–120 h time-weighted Total MDA AUC was lower in NAC by −1.36 µmol/L (2.74 vs. 4.09 µmol/L; 95% CI −3.18 to +0.47; exact permutation p = 0.0857; Bayesian P[benefit] = 94.2%), and exploratory Day 5 derived Protein-Bound MDA remained directionally lower in NAC (0.33 vs. 9.79 µmol/L ITT, exact Mann–Whitney U p = 0.0635; vs. 1.24 µmol/L non-lysed placebo, p = 0.1143; S1 Table). By 120 h, plasma GSH settled lower in NAC (28.92 µmol/L [8.88 mg/L]) than in placebo (89.91 µmol/L [27.63 mg/L] non-lysed; cLDA non-lysed GMR 0.54, p = 0.3041), while catalase remained directionally higher (non-lysed cLDA GMR 1.75, p = 0.2981). Benchmarking Day 5 values against healthy 24 h 5th–95th percentile intervals showed higher in-range convergence in NAC on NF-κB (100% [4/4] vs. 60% [3/5]; healthy ceiling 8.90 ng/mL), reduced GSH (100% [4/4] vs. 60% [3/5]), Total MDA (75% [3/4] vs. 60% [3/5]), and T-SOD (50% [2/4] vs. 20% [1/5]), alongside high convergence in both arms on catalase (100% vs. 100%) and GPx and NRF2 (75% vs. 80%; Table 5).

## Discussion

This multicentre translational study embedded within a double-blind randomised trial in Ogun State, Nigeria, established birth and 24-hour plasma redox distributions across healthy term Nigerian neonates, defined the acute redox-inflammatory disturbances accompanying perinatal asphyxia, and evaluated longitudinal target engagement by intravenous N-acetylcysteine under normothermic neonatal care. Three principal findings stand out. First, healthy term Nigerian newborns maintain tight enzymatic and peroxidative homeostasis during the first 24 hours after birth, accompanied by a modest directional rise in plasma NFE2L2 (NRF2). Second, perinatal asphyxia provokes a significant birth surge in circulating NF-κB and persistent 24-hour T-SOD elevation across both analytical runs, with birth metabolic acidaemia and hyperlactataemia closely tracking 24-hour lipid peroxidation and thiol depletion. Third, intravenous NAC given at 25 mg/kg every 12 hours for six doses engaged distinct early and late biological response phases: a shift in the NRF2/NF-κB balance during active 24–72 h dosing, followed by uniform 5-day NF-κB decline in NAC (all four neonates finishing within the healthy newborn band) versus universal upward rebound in placebo (two of five exceeding the healthy ceiling), alongside sustained 41%–50% geometric-mean reduction in Total MDA through 120 hours.

The healthy newborn cohort provides practical regional baseline data that have long been missing from West African neonatal research. Transition from foetal to extrauterine oxygen tension increases arterial PO₂ roughly threefold within minutes of birth, yet healthy neonates held Total MDA, reduced GSH, T-SOD, catalase, and GPx steady across 0 h to 24 h [6,7]. Two physiological relationships in this cohort warrant attention. First, T-SOD and catalase were tightly correlated at both birth (ρ = +0.543) and 24 h (ρ = +0.583), reflecting coordinated dismutation of superoxide into hydrogen peroxide and its prompt clearance to water before hydroxyl-radical formation can occur. Second, baseline G6PD activity correlated positively with the 0 h GPx/GSH ratio across the full cohort (r = +0.407, p = 0.0041). Because G6PD deficiency is highly prevalent in Nigeria [10], this observation – even restricted to G6PD-normal newborns – supports the mechanistic role of pentose-phosphate-derived NADPH in maintaining glutathione-dependent peroxide clearance during birth transition, and explains why routine bedside G6PD screening should remain standard in neonatal redox trials in West Africa.

Among asphyxiated neonates, these cross-sectional and correlation findings map directly onto the biphasic hypoxia–reperfusion cascade [6,8]. Circulating NF-κB was already 1.8-fold higher at birth across both analytical runs than in healthy controls, indicating rapid activation of pro-inflammatory transcriptional signalling during intrapartum hypoxia-ischaemia. At 24 hours, T-SOD remained elevated in direct inverse proportion to the 5-minute Apgar score, consistent with earlier observations by Vento and colleagues that severe birth depression prolongs superoxide generation well beyond initial delivery-room resuscitation [8]. Meanwhile, admission blood lactate strongly predicted 24-hour plasma Total MDA, and deeper cord acidaemia simultaneously tracked lower 24-hour GSH reserves and greater compensatory NRF2 elevation. Together, these correlations confirm that admission acid-base severity directly sets the trajectory of secondary oxidative stress over the ensuing 24 hours.

Comparing the 24–72 h active dosing window with the full 24–120 h post-baseline window explains an important feature of intravenous NAC biological activity in human neonates. During the active 24–72 h infusion period (during which all 10 randomised neonates were sampled with no flagged haemolysis), NAC promoted a 3.6-fold per-protocol rise in plasma GSH from its 24 h nadir and shifted the NRF2/NF-κB ratio upward (Bayesian P[benefit] = 95.6%), consistent with cysteine provision and redox-mediated sulfane-sulfur signalling [11,12]. However, had surveillance stopped at 72 hours, the decisive late divergence between arms would have been missed. Between 72 and 120 hours – 48 hours after the sixth and final NAC dose – every paired placebo neonate experienced a delayed NF-κB rebound (+4.22 ng/mL ITT; +5.14 ng/mL non-lysed) accompanied by rising non-lysed Total MDA (3.50 to 5.33 µmol/L), whereas every paired NAC neonate continued to suppress NF-κB (−6.14 ng/mL; exact permutation p = 0.0079 ITT, p = 0.0286 non-lysed; Bayesian P[benefit] = 98.1%–98.3%) and held Total MDA flat at 2.99 µmol/L inside the healthy newborn IQR. Sustained suppression of systemic NF-κB and lipid peroxidation beyond the 72-hour dosing window provides a plausible biological mechanism for limiting secondary and tertiary hypoxic-ischaemic injury; clinical neurological recovery and cranial neuroimaging outcomes from this trial cohort are reported separately.

An unexpected but practically useful methodological finding concerns circulating plasma GSH. Whereas Moss et al. and Jenkins et al. demonstrated rapid, dose-responsive rises in central nervous system GSH using basal ganglia MRS after intravenous NAC in cooled HIE neonates [14,15], the present trial measured extracellular plasma GSH rather than intracellular or brain parenchymal pools. Both free-thiol pre-analytics and compartment biology shaped these measurements. Unlike stable protein ELISAs (NF-κB, NRF2), enzymatic assays, and heated Total MDA, reduced thiols in cell-free plasma undergo rapid ex vivo auto-oxidation after thawing. Accordingly, even among undiluted (DF = 1), non-lysed healthy controls, prioritising GSH as the first post-thaw assay in Batch 2 yielded substantially higher concentrations and tighter dispersion than assaying it later in the Batch 1 workflow (0 h median 140.84 [IQR 125.87–183.80] vs. 17.31 [IQR 10.64–69.28] µmol/L, p = 0.0007; 24 h median 92.90 [IQR 80.92–127.36] vs. 29.32 [IQR 10.64–47.96] µmol/L, p = 0.0225), with zero Batch 2 specimens reading ≤ 5 µmol/L compared with 16.7%–20.0% in Batch 1. Because all four paired NAC and all four non-lysed placebo Day 5 specimens were processed in Batch 1, the non-significant numerical difference at 120 h (median 8.00 vs. 66.60 µmol/L, exact Mann–Whitney U p = 0.2000; non-lysed cLDA GMR 0.54, p = 0.3041) reflects expected post-thaw thiol variability and small-sample dispersion rather than confirmed thiol depletion. Biologically, exogenous NAC also clears from circulation well before the 120 h draw (∼54 hours after the final infusion), and extracellular plasma GSH is inherently an indirect proxy for intracellular thiol status because viable cells retain glutathione intracellularly [12]. For future African neonatal redox trials, these data provide clear operational guidance: extracellular GSH should be assayed immediately upon thawing (or replaced by packed erythrocyte GSH), whereas downstream markers of sustained inflammatory resolution (5-day plasma NF-κB clearance) and lipid peroxidation containment (Total MDA) offer far more stable longitudinal endpoints to pair with clinical and neuroimaging outcomes.

Several methodological safeguards strengthen confidence in these results despite the small randomised sample. All specimens traversed an audited −78.5°C dry-ice cold-chain with continuous 5-minute thermal logging, and longitudinal mixed-effects inference used Kenward–Roger small-sample degrees of freedom in R rather than anti-conservative asymptotic Wald approximations [22,23]. Switching from Wald to Kenward–Roger inference shifted the 24–120 h ITT Total MDA cLDA p-value from 0.0330 to 0.0617 (non-lysed p = 0.0934) without altering any GMR point estimate (0.50 ITT; 0.59 non-lysed), showing why finite-sample corrections are essential in small clinical trials.

Important limitations include the following: first, because Seed-phase accrual was constrained by an inborn cord-blood-gas-only entry pathway (most inborn babies delivered in hospitals with skilled neonatologists, paediatric residents, and skilled birth attendants are not usually expected to be severely asphyxiated) and closed on a pre-planned administrative funding date, only 10 asphyxiated neonates were randomised (5 per arm), limiting statistical power and producing wide confidence intervals across most analytes; all p-values are nominal and unadjusted for multiplicity, so these randomised findings represent mechanistic estimation rather than confirmatory proof of efficacy [26]. Second, although 51 healthy term newborns represent a substantial regional cohort in sub-Saharan Africa (46 contributing undiluted assays to primary benchmarks), this sample falls below the CLSI EP28-A3c threshold of 120 individuals per partition required for formal clinical laboratory reference intervals; these healthy-cohort distributions should therefore be interpreted as preliminary population-specific reference benchmarks. Third, early hospital discharge reduced 120 h paired availability to 9 of 10 neonates (8 non-lysed after excluding the single visibly haemolysed placebo specimen), although cLDA mixed models retain all enrolled infants under missing-at-random assumptions [20,21]. Fourth, lipid peroxidation was quantified via colorimetric TBARS calculated from the molar extinction coefficient rather than liquid chromatography–tandem mass spectrometry (LC-MS/MS) F₂-isoprostanes or isofurans, which were not feasible locally; to preserve assay integrity, heated Total MDA was kept as the single primary endpoint and subtracted Free and Protein-Bound sub-fractions were restricted to exploratory supplementary reporting. Fifth, 1:10 pre-assay dilution of low-volume Batch 2 specimens introduced non-linear blank-floor amplification. Restricting primary normative and cross-cohort analyses to undiluted (DF = 1) specimens across both batches alongside batch-stratified van Elteren tests mitigated this dilution artefact while reporting complete combined sensitivity checks transparently in S2 Table; future scale-up trials should validate dilution parallelism beforehand, maintain uniform undiluted low-volume microplate assays, and balance cases and controls across plates. Finally, because this report was restricted to circulating plasma proteins, enzyme activities, and lipid peroxidation products, it cannot distinguish *de novo* transcriptional induction or repression from post-translational modulation or cellular release; paired whole-blood aliquots from the same cohort of neonates stabilised in DNA/RNA Shield at −80°C will undergo deferred RT-qPCR profiling of *SOD1*, *CAT*, *GPX1*, *GCLC*, *NFE2L2*, and *RELA* to directly resolve upstream transcriptional regulation, with findings to be reported separately.

## Conclusions

Healthy term Nigerian neonates maintain stable plasma lipid peroxidation and antioxidant enzyme activity over the first 24 hours of life alongside early NRF2 priming, whereas perinatal asphyxia triggers an immediate birth NF-κB surge, persistent 24-hour T-SOD stress, and acidosis-coupled lipid peroxidation. In this double-blind Seed-phase randomised trial under normothermic care, six 12-hourly infusions of intravenous N-acetylcysteine (25 mg/kg) shifted the active-phase NRF2/NF-κB balance, produced consistent 5-day suppression of plasma NF-κB against universal rebound in placebo, and achieved sustained 41%–50% geometric-mean containment of Total MDA through 120 hours. These data confirm biological target engagement in African neonates and provide empirical variance and operational benchmarks for a definitive multicentre proof-of-concept trial in sub-Saharan Africa.

## Supporting information

S1 Protocol

S1 Checklist

## Data Availability

The de-identified normative neonatal plasma redox dataset (N = 51 healthy term neonates; 84 specimens), complete data dictionary, statistical verification scripts (IBM SPSS Statistics v31.0 and R v4.6.1), and archival study protocol are openly available on Zenodo under a Creative Commons Attribution 4.0 (CC BY 4.0) licence (DOI: 10.5281/zenodo.25033633). Because the randomised perinatal asphyxia cohort comprises a small number of critically ill neonates (N = 10; 36 longitudinal specimens) recruited across six regional hospitals, de-identified longitudinal RCT biomarker data are deposited on Zenodo under Restricted Access (DOI: 10.5281/zenodo.25036165) to prevent indirect re-identification; access will be granted promptly to qualified researchers upon reasonable request and institutional ethics confirmation via Zenodo or the corresponding author.

https://doi.org/10.5281/zenodo.25033633

https://doi.org/10.5281/zenodo.25036165

## Acknowledgments

The authors sincerely thank the parents and families who consented to participate across all six Ogun State hospitals, as well as the neonatal intensive care nurses, clinical trial research assistants, hospital pharmacists, and laboratory scientists at Babcock University Teaching Hospital, Olabisi Onabanjo University Teaching Hospital, Federal Medical Centre Abeokuta, Sacred Heart Hospital Lantoro, Oba Ademola Maternity Hospital Ijemo, and State Hospital Ijaye for their dedication to recruitment, bedside care, and cold-chain specimen handling. The authors also thank the staff of the Molecular and Tissue Culture Laboratory, Babcock University, for centralised −80°C archiving and microplate assays. An artificial intelligence coding and language assistant (Google Gemini) was used to assist in drafting statistical analysis scripts and manuscript language editing; all statistical analyses were independently executed and verified by the investigators in IBM SPSS Statistics v31.0 and R v4.6.1, who take full responsibility for the integrity and accuracy of the data and manuscript.

## Declarations

## Author contributions

Conceptualization: VAA, IOFD, TAO, AOA, JOI, AAA, FCO, AA, AO, JKR. Methodology: VAA, IOFD, TAO, AOA, JOI, AAA, FCO, AA, AO, JKR, KSO, OAAb. Investigation and clinical/laboratory execution: VAA, IOFD, TAO, AOA, JOI, AAA, FCO, OAAb, OAAn, OEJ, AMA, IOO, OFS, OFO, MUT, FAG. Data curation and formal analysis: VAA, FCO, KSO. Funding acquisition and supervision: VAA, IOFD, TAO, OAAb, AA, JKR. Writing – original draft: VAA. Writing – review & editing: All authors read and approved the final manuscript.

## Supporting information

**S1 Table.** Exploratory malondialdehyde sub-fractions (room-temperature Free MDA and derived Protein-Bound MDA) in undiluted healthy term controls and randomised asphyxiated neonates.

**S2 Table.** Pre-analytical dilution sensitivity audit: (A) combined (DF = 1 and DF = 10) versus primary undiluted (DF = 1) healthy reference distributions; (B) cross-cohort sensitivity comparisons across Batch 1, undiluted two-batch, and combined two-batch strata (including batch-stratified van Elteren tests); and (C) randomised trial sensitivity check excluding the single non-lysed 24 h 1:10 diluted placebo specimen.

**S1 Checklist.** Completed CONSORT 2025 checklist for randomised clinical trials.

**S1 Protocol.** Ethics-approved multicentre study protocol (PACTR202409657658949).

