## Supplementary material for "Plasma redox profiles in healthy term Nigerian neonates and pharmacodynamic modulation by intravenous N-acetylcysteine in perinatal asphyxia: A multicentre, double-blind, randomised controlled trial": S1 Protocol

**ARCHIVAL STUDY PROTOCOL — VERSION 1.0 (SEED PHASE CLOSEOUT ARCHIVE, NOVEMBER 2026)**

### Effect of N-acetylcysteine on clinical outcomes and transcriptional and biochemical redox profiling in perinatal asphyxia: Protocol for a multicentre, double-blind randomised controlled trial in Ogun State, Nigeria

**Short Title:** NAC in perinatal asphyxia: Clinical, biochemical, and transcriptional RCT protocol


**Authors:** Victor Ayodeji Ayeni[1,2]*, Iyabode Olabisi Florence Dedeke[3,4], Tinuade Adetutu Ogunlesi[5], Adesola Olubunmi Adekoya[1], John Osaigbovoh Imaralu[6], Adebayo Adekunle Akadri[6], Faith Chidiebube Ogbonnaya[2], Akinmade Adepoju[7], Adesola Oyelese[8], Kolawole Sunday Oritogun[9], Olumide Adetokunbo Abiodun[10], Oluwaseun Abiodun Anifowose[11], Adetola Olabisi Daini[12], Olusoji Edward Jagun[13], Adewale Mukaila Alayo[14], Idayat Omobolaji Oguntade[3], Omotayo Felicia Salami[15], Oluwole Fiwawola Olatunji[15], Mary Umoh Thompson[11], Fatai Adekunle Gbadebo[16], Abolanle A. A. Kayode[2], Olalekan Ademola Kemiki[17,18], James Kweku Renner[1]

1. Department of Paediatrics, Babcock University, Ilishan-Remo, Ogun State, Nigeria
2. Department of Biochemistry, Babcock University, Ilishan-Remo, Ogun State, Nigeria
3. Department of Paediatrics, Federal Medical Centre, Abeokuta, Ogun State, Nigeria
4. Sacred Heart Hospital, Abeokuta, Ogun State, Nigeria
5. Department of Paediatrics, Olabisi Onabanjo University Teaching Hospital, Sagamu, Ogun State, Nigeria
6. Department of Obstetrics & Gynaecology, Babcock University, Ilishan-Remo, Ogun State, Nigeria
7. Department of Community Medicine & Primary Care, Babcock University Teaching Hospital, Ilishan-Remo, Ogun State, Nigeria
8. Department of Haematology, Babcock University, Ilishan-Remo, Ogun State, Nigeria (Current address: Department of Pathology, Dunedin School of Medicine, University of Otago, Dunedin, New Zealand)
9. Department of Community Medicine & Primary Care, Olabisi Onabanjo University, Ago-Iwoye, Ogun State, Nigeria
10. Department of Community Medicine & Primary Care, Babcock University, Ilishan-Remo, Ogun State, Nigeria
11. Department of Radiology, Babcock University, Ilishan-Remo, Ogun State, Nigeria
12. Department of Radiology, Babcock University Teaching Hospital, Ilishan-Remo, Ogun State, Nigeria
13. Department of Obstetrics & Gynaecology, Olabisi Onabanjo University Teaching Hospital, Sagamu, Ogun State, Nigeria
14. Department of Obstetrics & Gynaecology, Federal Medical Centre, Abeokuta, Ogun State, Nigeria
15. Department of Anaesthesia & Intensive Care, Babcock University, Ilishan-Remo, Ogun State, Nigeria
16. Department of Paediatrics, State Hospital, Abeokuta, Ogun State, Nigeria
17. Department of Medical Laboratory Science, Babcock University, Ilishan-Remo, Ogun State, Nigeria.
18. Department of Molecular and Tissue Culture Laboratory, Babcock University, Ilishan-Remo, Ogun State, Nigeria.

***Corresponding Author:** Dr. Victor Ayodeji Ayeni, Department of Paediatrics, Benjamin Carson (Snr.) College of Health & Medical Sciences, Babcock University / Babcock University Teaching Hospital, Ilishan-Remo, Ogun State, Nigeria. Email:


#### Declarations and Metadata

Data Availability Statement: De-identified normative plasma redox data ($N = 51$ healthy term controls; 84 specimens) and study documentation are archived openly on Zenodo under a Creative Commons Attribution 4.0 (CC BY 4.0) licence. To prevent indirect re-identification in the small randomised perinatal asphyxia cohort ($N = 10$ neonates; 36 longitudinal specimens), de-identified trial clinical, neuroimaging, and serial biomarker datasets are deposited on Zenodo under Restricted Access and are available to qualified investigators upon reasonable request and institutional ethics confirmation. Archived DNA/RNA Shield whole-blood specimens for the deferred ancillary RT-qPCR molecular sub-study remain unassayed for a separate deferred molecular sub-study.


Funding: This work was supported, in whole or in part, by the Gates Foundation through Grand Challenges Nigeria, managed by the Nutrition Society of Nigeria (Grant INV-045870). The conclusions and opinions expressed are those of the authors alone and shall not be attributed to the Gates Foundation or Grand Challenges Nigeria. Primary clinical operations of this multicentre trial—including study logistics, point-of-care safety monitoring, neuroimaging, and core antioxidant biochemical assays—are supported by research grant funding from Grand Challenges Nigeria (Grant Number: GCNg25MNCH1SEED006) awarded to V.A.A. (Principal Investigator). Reagents for plasma malondialdehyde (MDA) quantification (assayed as part of the ethics-approved parent plasma oxidative-biomarker panel) as well as the deferred ancillary transcriptional sub-study (DNA/RNA Shield stabilisation, and planned RNA extraction, cDNA synthesis, and RT-qPCR quantification of redox and regulatory genes for a separate deferred molecular sub-study) are self-funded by V.A.A. The funders had no role in study design, data collection and analysis, decision to publish, or preparation of this protocol.


**Competing Interests:** The authors declare that no competing interests exist.

**Trial Registration:** Pan African Clinical Trial Registry (pactr.samrc.ac.za) Identifier: PACTR202409657658949.

#### Abstract


**Background:** Perinatal asphyxia (PA) remains a primary driver of neonatal mortality in Nigeria, contributing significantly to the global burden of newborn deaths and long-term neurodevelopmental disabilities. While therapeutic hypothermia is the standard of care in developed nations, its high cost, requirement for stable electricity, and specialized manpower make it largely inaccessible in LMICs. Recent trials (such as the HELIX trial) have also questioned the efficacy of hypothermia in resource-constrained settings. There is an urgent need for a feasible, low-cost alternative. N-acetylcysteine (NAC), a known antioxidant, cysteine donor, and glutathione restorer with a well-established safety profile in neonates, presents a promising neuroprotective alternative. Beyond its biochemical role, NAC is known to modulate gene expression by activating Nuclear Factor Erythroid 2-Related Factor 2 (NFE2L2/NRF2) and inhibiting Nuclear Factor Kappa-Light-Chain-Enhancer of Activated B Cells (RELA/NF-κB). This study seeks to evaluate NAC as a therapeutic option to improve clinical outcomes and characterize the temporal relationship between systemic reactive oxygen species (ROS), biochemical antioxidant responses, and transcriptional redox profiling in asphyxiated newborns.

Methods and Design: This is a multicentre, longitudinal, double-blind, placebo-controlled RCT incorporating a deferred ancillary molecular transcriptomics sub-study across six hospitals in Ogun State, Nigeria. Inborn term neonates are recruited and assigned across three groups: Group A (Asphyxiated + NAC), Group B (Asphyxiated + Placebo), and Group C (Healthy Controls), with a calculated target sample size of 14 neonates per randomised arm [28 total across NAC and placebo] (42 across the three arms). Perinatal asphyxia is defined by satisfying at least two of three parameters: (i) 5-minute Apgar score $\leq 5$ ($< 6$); (ii) requirement for positive-pressure ventilation $\geq 2$ minutes; or (iii) umbilical cord or early blood gas showing pH $\leq 7.00$, Base Excess $\leq -12$ mmol/L, or Lactate $> 10.0$ mmol/L. Group A receives intravenous NAC 25 mg/kg infused over 60 minutes every 12 hours for 6 doses, starting within 4 to 6 hours of birth, while Group B receives an equivalent volume of normal saline placebo alongside standard supportive care. Primary clinical outcomes are survival to discharge and clinical recovery assessed via daily Thompson scores, quantitative transfontanelle ultrasonography (Day 3, Day 8, and Month 1), and Day 8 Brain MRI. Blood collected at birth (cord), 24h, 72h, and 120h (at birth and 24h in healthy controls) is preserved under an ultra-low temperature dry-ice cold-chain protocol to assay plasma malondialdehyde (MDA), reduced glutathione (GSH), SOD, CAT, GPx, and regulatory proteins (NRF2 and NF-κB via ELISA), while parallel DNA/RNA Shield-stabilised whole-blood aliquots are archived at −80°C for deferred RT-qPCR mRNA profiling (SOD1, CAT, GPX1, GCLC, NFE2L2, and RELA) for a separate deferred molecular sub-study. Safety is monitored via serial mean arterial blood pressure and point-of-care prothrombin time assessments with strict bedside stopping rules.

**Discussion:** This research is innovative in its attempt to repurpose an accessible antioxidant (NAC) to address a major cause of neonatal death in Nigeria while simultaneously establishing local molecular baselines and pharmacogenomic proof of mechanism in African neonates. Findings from this trial may inform the modification of neonatal care protocols across LMICs, potentially reducing mortality and the socioeconomic burden associated with birth asphyxia.

**Trial Registration:** Pan African Clinical Trial Registry (PACTR202409657658949).


#### Abbreviations

AE – Adverse Event
ANC – Antenatal Care
ARE – Antioxidant Response Element
BUTH – Babcock University Teaching Hospital
CAT – Catalase
DALYs – Disability-Adjusted Life Years
DTNB – 5,5'-Dithiobis-(2-nitrobenzoic acid) (Ellman's Reagent)
FMC – Federal Medical Centre
FFP – Fresh Frozen Plasma
G6PD – Glucose-6-phosphate dehydrogenase
GCL / GCLC – Glutamate-Cysteine Ligase / Catalytic Subunit
GP / GPX1 – Glutathione Peroxidase / Glutathione Peroxidase 1

GSH – Reduced Glutathione

HIE – Hypoxic-Ischaemic Encephalopathy

HREC – Health Research Ethics Committee

IKK – IκB Kinase

IP – Interventional Product

KEAP1 – Kelch-like ECH-associated protein 1

LME – Linear Mixed-Effects

LMICs – Low- and Middle-Income Countries

MABP – Mean Arterial Blood Pressure

MDA – Malondialdehyde

NAC – N-Acetylcysteine

NFE2L2 / NRF2 – Nuclear factor erythroid 2-related factor 2

NF-κB / RELA – Nuclear factor kappa-light-chain-enhancer of activated B cells / v-rel avian reticuloendotheliosis viral oncogene homolog A (p65)

OAM – Oba Ademola Maternity Hospital

OOUTH – Olabisi Onabanjo University Teaching Hospital

OSH / SHA – Ogun State Hospital, Abeokuta

PA – Perinatal Asphyxia

PHI – Protected Health Information

PT – Prothrombin Time

PUFAs – Polyunsaturated Fatty Acids

RCT – Randomised Controlled Trial

REDCap – Research Electronic Data Capture

ROS – Reactive Oxygen Species

RT-qPCR – Reverse Transcription Quantitative Real-Time Polymerase Chain Reaction

SDG – Sustainable Development Goal

SHH – Sacred Heart Hospital

SOD / SOD1 – Superoxide Dismutase / Superoxide Dismutase 1

SSA – Sub-Saharan Africa

TBARS – Thiobarbituric Acid Reactive Substances

TH – Therapeutic Hypothermia

ULT – Ultra-Low Temperature

### Introduction

#### Background and Clinical Rationale

Nigeria is one of the countries with a significant proportion of global neonatal mortality, with a neonatal mortality rate of 33/1000 live births [1]. Newborn deaths in Sub-Saharan Africa (SSA) account for 38 percent of global neonatal mortality, largely due to preventable causes such as perinatal asphyxia (PA) [2]. Perinatal asphyxia is a condition of impaired gas exchange or inadequate blood flow that leads to persistent hypoxaemia and hypercarbia occurring in temporal proximity to labour and delivery [3]. It has remained a primary driver of neonatal mortality and long-term neurological disabilities across the world, with a disproportionately high burden occurring in low- and middle-income countries (LMICs) [4–6]. Perinatal asphyxia in SSA accounts for 46 percent of global deaths from PA and is a major contributor to neurodevelopmental morbidities among survivors [2]. Nigeria, with its high population in the subregion, makes a significant contribution to these disheartening percentages [2]. Concerted efforts to prevent or treat PA will therefore form an integral part of the global health agenda, reducing preventable newborn deaths as captured in Sustainable Development Goal (SDG) 3.2 [7,8].

Prevention is key in the management of PA. Measures like the training of health workers in proper resuscitative techniques have been only partially effective in reducing the prevalence of this clinical condition, as only 50.7% of deliveries in Nigeria had a skilled birth attendant present and 49.0% of deliveries were institutional deliveries, according to a recent survey [9], with resultant high rates of morbidity and mortality. Furthermore, many families are poor and are forced to pay out of pocket for deliveries, thereby resulting in the preference for traditional birth homes [9].

Therapeutic hypothermia (TH) is the treatment modality with a high level of recommendation for long-term impact, based on prospective studies done in developed countries [10,11]. This intervention, however, requires expensive gadgets, trained manpower, and constant electricity power supply which is often erratic in resource-constrained settings like Nigeria and many SSA countries. In addition, studies done in LMICs have failed to reproduce the effectiveness of therapeutic hypothermia in the management of PA, as shown in the largest multi-country HELIX trial carried out in seven tertiary neonatal intensive care units across three countries [12] and a recent meta-analysis [13]. The HELIX trial showed that not only is TH ineffective in these settings, but it could actually increase mortality [12]. It is thought that neonates from LMICs exhibit a different clinical phenotype involving intrauterine growth restriction, malnutrition, and chronic intrauterine hypoxia [12]. Despite standard supportive therapy to halt injury and prevent complications, short-term mortality and long-term morbidities remain unacceptably high [6,14,15]. Therefore, the search for an effective, context-appropriate pharmacological treatment modality that is both biologically active and logistically feasible in LMICs where most cases of PA occur is an urgent priority [16].

#### Pathophysiology: Reactive Oxygen Species, Lipid Peroxidation, and Endogenous Antioxidant Defences

The hypoxic state associated with PA affects physiological and biochemical processes in the body with resultant oxidative stress. During this process, free radicals are generated with injurious impacts at the cellular and tissue levels [17]. These damaging effects are responsible for about 42 million disability-adjusted life years (DALYs) [2]. The pathophysiology of PA involves a cascade of biochemical events encompassing mitochondrial dysfunction, excitotoxicity, and oxidative stress, which all culminate in neuronal cell injury and systemic organ dysfunction [18,19]. The hallmark of this process is the excessive generation of reactive oxygen species (ROS) – including hydrogen peroxide ($H_2O_2$), superoxide anions ($O_2^{\bullet-}$), and hydroxyl radicals ($\bullet OH$) – during the hypoxia-reoxygenation episodes. The baby initially suffers a deprivation of oxygen followed by a reoxygenation process; this restoration normally comes in the form of a sudden influx of molecular oxygen which overwhelms the neonatal redox system [18,20].

The factors that make the neonatal brain particularly vulnerable to this oxidative insult include a high baseline oxygen consumption, a high concentration of unsaturated fatty acids – specifically polyunsaturated fatty acids (PUFAs) – abundant free iron capable of catalysing the Fenton reaction, and immature endogenous antioxidant enzyme systems [18,21]. These vulnerabilities amplify the impact of ROS and make oxidative stress the central pathophysiology in hypoxic-ischaemic encephalopathy (HIE). Importantly, ROS excess leads to lipid peroxidation in a chain reaction where free radicals attack membrane PUFAs, resulting in impaired membrane fluidity, structural disruption, protein oxidation, DNA damage, and cell death [18,22]. A widely recognised stable end-product of lipid peroxidation is malondialdehyde (MDA). Elevated MDA levels in plasma or tissue serve as a reliable biomarker of cumulative oxidative injury and have been consistently associated with the severity of asphyxia and neurological outcomes in neonates [20,23]. Notably, a study by Kuti et al. [20] demonstrated that asphyxiated newborns in Ilesa, Nigeria, exhibit severe antioxidant deficit characterised by significantly lower antioxidant status and markedly elevated MDA and total oxidant status in cord blood.

To counteract oxidative stress, the body utilises an antioxidant defence system comprising non-enzymatic free radical scavengers such as reduced glutathione (GSH) and enzymatic antioxidants such as superoxide dismutase (SOD1), catalase (CAT), and glutathione peroxidase (GPX1), regulated by transcription factors including nuclear factor erythroid 2-related factor 2 (NRF2, encoded by NFE2L2) and nuclear factor kappa-light-chain-enhancer of activated B cells (NF-κB, working through the RELA/p65 subunit) [17,24,25]. Previous research has shown that SOD, catalase, and GPX levels were significantly altered in the cord blood of asphyxiated newborns and at 24 hours, mirroring the degree of free radical injury following asphyxia in both animal and human models [17]. However, in the setting of severe PA, the endogenous expression and activity of these enzymes are often insufficient to neutralise the massive surge in ROS [18,22].

##### The Molecular Redox Switch: NFE2L2 (NRF2) and RELA (NF-κB) Balance

The dynamic interplay between two major transcriptional regulators – NFE2L2 (NRF2), which promotes antioxidant defence, and RELA (NF-κB p65), which drives inflammation – governs the cellular response to oxidative stress. The balance between these pathways acts as a central determinant of cellular fate, deciding whether cells recover or progress toward secondary neuronal injury and apoptosis [24,25].

Under homeostatic conditions, Kelch-like ECH-associated protein 1 (KEAP1) holds NRF2 in the cytoplasm and targets it for ubiquitination and proteasomal degradation. Under oxidative stress as occurs in perinatal asphyxia, conformational changes occur in KEAP1 that prevent normal NRF2 degradation, leading to the accumulation of NRF2 and its translocation into the nucleus [24]. In the nucleus, NRF2 binds to Antioxidant Response Elements (AREs) in the promoter regions of multiple cytoprotective genes to induce the transcription of SOD1, CAT, GPX1, and GCLC (glutamate-cysteine ligase catalytic subunit), thereby enhancing the capacity of cells to neutralise ROS [18,24].

Conversely, the NF-κB pathway (acting via the RELA p65 subunit) serves as a central mediator of inflammation. Inhibitory IκB proteins sequester NF-κB dimers in the cytoplasm under normal situations. However, oxidative stress and hypoxia activate the IκB kinase (IKK) complex, leading to IκB degradation and NF-κB translocation into the nucleus [25], where it induces the transcription of pro-inflammatory cytokines (such as IL-1β, TNF-α, and IL-6), adhesion molecules, and chemokines, exacerbating microglial activation and neuronal injury. In unmodified PA, this molecular switch often shifts deleteriously toward NF-κB-mediated inflammation.

##### Transcriptional Targets and the Non-Enzymatic Glutathione Shield

The transcriptional targets of the NRF2 pathway—SOD1, CAT, GPX1, and GCLC—constitute the core enzymatic machinery responsible for handling ROS and restoring redox balance:

- **Superoxide Dismutase 1 (SOD1)**: SOD1 is the first-in-line enzymatic response to oxidative stress. It catalyses the dismutation of superoxide anion ($O2^{•−}$) into hydrogen peroxide ($H2O2$), preventing the accumulation of reactive superoxide radicals that damage mitochondrial and cytosolic structures. In PA, the surge in superoxide anion overwhelms available SOD1 activity, exacerbating mitochondrial dysfunction [18].
- **Catalase (CAT) and Glutathione Peroxidase 1 (GPX1):** CAT has a high catalytic capacity but relatively low affinity for $H_2O_2$, making it most effective during acute oxidative bursts when $H_2O_2$ concentrations are elevated. Conversely, GPX1 has a high affinity for $H_2O_2$ and organic lipid peroxides, making it critical for neutralising persistent oxidative stress. Importantly, GPX1 activity depends directly on the availability of reduced glutathione (GSH) [24]. Accumulating $H_2O_2$ resulting from inadequate CAT and GPX1 levels undergoes Fenton reactions in the presence of free iron to generate hydroxyl radicals (•OH), the most toxic ROS species [24].
- **Glutamate-Cysteine Ligase Subunit (GCLC) and Reduced Glutathione (GSH):** GSH is the most abundant intracellular non-protein thiol, acting both by directly scavenging ROS and by serving as an essential cofactor for GPX1 to break down $H_2O_2$ and lipid peroxides [18]. During hypoxia-reoxygenation in PA, GSH stores are rapidly depleted. The synthesis of GSH depends on two factors: the rate-limiting enzyme glutamate-cysteine ligase (whose catalytic subunit is encoded by GCLC, which catalyses the formation of γ-glutamylcysteine) and the availability of L-cysteine as the rate-limiting substrate [26]. Neonates are uniquely vulnerable to GSH depletion during oxidative stress because of their limited cysteine reserves and immature transsulfuration pathways [18,26].

##### Mechanism of Action and Clinical Evidence for N-Acetylcysteine (NAC)

Several neuroprotective pharmacological agents with antioxidant properties have been investigated for PA, including erythropoietin, melatonin, allopurinol, and N-acetylcysteine (NAC) [16,17]. Of these, NAC – a thiol-containing compound and precursor to L-cysteine – has been tested in animal and human models with promising pharmacokinetic and safety profiles [26–30]. Its therapeutic potential in PA is anchored on three synergistic mechanisms:

- **Cysteine Donor and Glutathione Precursor:** When administered, NAC undergoes deacetylation to yield cysteine, which is utilised by GCL (via its GCLC catalytic subunit) to accelerate intracellular GSH synthesis. This NAC-cysteine pathway effectively bypasses the neonatal developmental bottleneck in transsulfuration, rapidly replenishing depleted GSH stores and restoring GPX1 functionality [26]. GCLC thus serves as the molecular bridge between NAC administration and intracellular antioxidant restoration.
- **Direct Scavenging of ROS:** The free thiol (-SH) group of NAC directly neutralises ROS such as hydroxyl radicals (•OH), hypochlorous acid (HOCl), and nitrogen-derived oxidants during the acute reperfusion phase of PA, limiting lipid peroxidation and cellular injury [18,26].
- **Dual Modulation of Redox-Sensitive Transcription Factors:** NAC facilitates the activation of NFE2L2 (NRF2) while inhibiting IKK activity and reducing ROS-mediated signalling events that trigger nuclear translocation of RELA (NF-κB), thereby dampening pro-inflammatory cytokine transcription (TNF-α, IL-1β) and shifting the cellular environment toward a pro-survival, anti-inflammatory state [24,25].

Preclinical studies strongly support these mechanisms. In rodent models of neonatal hypoxia-ischaemia, maternal and postnatal NAC administration significantly reduced brain concentrations of NF-κB p65, IL-6, and TNF-α [31], and combining NAC with systemic hypothermia reduced brain infarct volume by over 90% (21.5 $mm^3$ vs. 240.85 $mm^3$ in hypothermia-only controls) [32]. Similarly, in newborn piglets subjected to hypoxia-reoxygenation, N-acetylcysteine amide reduced cortical IL-1β by 48%, suppressed NF-κB, reduced intranuclear proteolytic activity in Purkinje cells, and preserved mitochondrial integrity [27].

In human neonates, NAC has a long-standing safety track record in treating paracetamol toxicity, including preterm and term infants exposed to massive accidental or transplacental overdoses without neurological or hepatotoxic sequelae [33,34]. In a randomised controlled trial of pregnancies complicated by chorioamnionitis (Triple I), antenatal and postnatal

NAC proved safe, stabilised foetal middle cerebral artery flow, and modulated systemic cytokines [28,35]. Furthermore, Jenkins et al. [28,29] demonstrated in dose-escalation pharmacokinetic trials in neonates with HIE that intravenous NAC (25–40 mg/kg/dose every 12 hours) is safe, well-tolerated, increases anti-inflammatory interleukin-1 receptor antagonist (IL-1Ra), and reduces pro-inflammatory VEGF. Also, Moss et al. [30] demonstrated via magnetic resonance spectroscopy (MRS) in human neonates with HIE that NAC crosses the blood-brain barrier and rapidly increases basal ganglia GSH levels from 1.64 mM to 1.93 mM within 12–30 minutes of infusion, confirming that central nervous system oxidative stress responds directly to NAC replenishment.

#### Statement of the Problem and Gaps in Literature

Despite the high burden of PA in Nigeria—accounting for 25–30% of newborn deaths [6,14,15]—and the proven ineffectiveness of therapeutic hypothermia in LMIC trials [12,13], there is currently no validated pharmacological agent in routine clinical protocols across Sub-Saharan Africa to treat the severe antioxidant deficit characteristic of asphyxiated neonates [16,20]. Several critical gaps in the literature must be addressed to translate NAC into routine bedside care in Africa:

- There is virtually no published data on NFE2L2 (NRF2) or RELA (NF-κB p65) mRNA expression profiles or normal reference baselines for redox gene expression in healthy or asphyxiated Nigerian neonates. Without local biological baselines from healthy African neonates, clinicians and researchers lack an accurate yardstick to quantify the severity of molecular deviation in PA or calibrate therapeutic recovery.
- Furthermore, previous human neonatal studies evaluating NAC in HIE were conducted in high- income settings where all infants simultaneously underwent therapeutic hypothermia [28–30]. This trial was designed to evaluate the standalone efficacy of NAC as a primary pharmacological neuroprotectant alongside standard supportive care in a setting where hypothermia is unavailable or contraindicated.
- Biochemical enzyme assays reflect the lagging state of cellular damage after tissue injury has occurred. The precise lead-lag temporal relationship between early transcriptional activation (mRNA fold-change at 24h) and subsequent enzymatic protein synthesis (at 72h and 120h) remains unknown in human neonates. Determining whether mRNA markers (such as NFE2L2 or GPX1) offer earlier, more sensitive signals of clinical recovery than spectrophotometric assays is vital for proactive molecular surveillance.

#### Conceptual Framework

This master protocol is guided by a four-level Multilevel Mechanistic Framework illustrating how NAC exerts its neuroprotective effects across the biological hierarchy:

- **Level 1 – The Chemical Buffer (Immediate):** NAC directly scavenges free radicals (lowering lipid peroxidation and plasma MDA) while supplying L-cysteine to replenish intracellular GSH, restoring the neonate's primary non-enzymatic antioxidant shield.
- **Level 2 – The Transcriptional Trigger (Early):** Improvement in the intracellular redox state facilitates the dissociation of NRF2 from KEAP1 and inhibits IKK activation, driving an upregulation of NFE2L2 mRNA and a downregulation of RELA mRNA (shifting the NFE2L2:RELA ratio toward pro-survival signalling).
- **Level 3 – The Translational and Enzymatic Output (Delayed):** Elevated NFE2L2 mRNA increases nuclear NRF2 protein levels, inducing the transcription and subsequent translation of downstream cytoprotective target genes (SOD1, CAT, GPX1, and GCLC), thereby enhancing functional enzymatic detoxification capacity.
- **Level 4 – The Bedside Clinical Outcome:** The restoration of systemic and cerebral redox homeostasis manifests as convergence of the neonate's molecular and biochemical profile toward the healthy Nigerian baseline, translating clinically into accelerated normalisation of the Thompson score, preserved neuroimaging architecture on Transfontanelle Ultrasound and Day 8 Brain MRI, and improved neonatal survival.

#### Research Aims, Objectives, and Hypotheses

**Overall Aim:** To determine the effect of N-acetylcysteine on clinical recovery, survival, and neuroimaging outcomes, and to characterize the temporal relationship between systemic ROS levels, transcriptional redox profiling, and biochemical antioxidant responses in neonates with perinatal asphyxia relative to healthy neonates in Ogun State, Nigeria.

Primary and Secondary Clinical Objectives:

1. To determine the effect of N-acetylcysteine on survival rates and duration to clinical recovery (using the Thompson score, transfontanelle ultrasonography at Days 3, 8, and 1 month, and Brain MRI on Day 8) in babies with perinatal asphyxia.
2. To monitor the safety profile of intravenous N-acetylcysteine in neonates with perinatal asphyxia through 4-hourly haemodynamic monitoring (mean arterial blood pressure) and serial prothrombin time (PT) assessments.

Translational and Molecular Objectives:

3. To establish local biological baselines for plasma oxidative stress and antioxidant biomarkers—malondialdehyde (MDA), reduced glutathione (GSH), SOD, CAT, GPx, NRF2, and NF-κB (parent approved plasma panel)—and, in a deferred ancillary molecular sub-study (pending supplementary HREC approval), baseline mRNA expression of selected redox and regulatory genes (SOD1, CAT, GPX1, GCLC, NFE2L2, and RELA) in healthy Nigerian neonates at birth and 24 hours.
4. To quantify and compare longitudinal oxidative biomarker profiles (MDA, GSH, SOD, CAT, GPX, NRF2, and NF-κB) between NAC-treated, placebo-treated, and healthy cohorts from birth through 120 hours of life.
5. To determine the extent of mRNA expression convergence toward healthy baselines in NAC-treated versus placebo-treated neonates over the 120-hour timeline, and to evaluate the effect of NAC on the NFE2L2:RELA transcriptional ratio as a marker of pro-survival signalling (Deferred Ancillary Molecular Sub-Study — pending supplementary HREC approval; no RT-qPCR assays performed during Seed phase).
6. To determine the temporal lead-lag relationship between mRNA expression levels, corresponding biochemical enzyme activities, and oxidative stress markers, and to compare the diagnostic sensitivity of molecular (mRNA) markers versus traditional biochemical markers in reflecting clinical recovery trajectories (Deferred Ancillary Molecular Sub-Study — pending supplementary HREC approval).

Study Hypotheses (Null):

$H_0$1: N-acetylcysteine administration does not significantly improve survival rates, shorten the duration to Thompson score recovery, or reduce neuroimaging injury compared to placebo in neonates with perinatal asphyxia.

$H_0$2: There is no significant difference in longitudinal systemic ROS levels (MDA) and antioxidant enzyme activities (GSH, SOD, CAT, GPX) among NAC-treated, placebo-treated, and healthy cohorts over the 120-hour study period.

$H_0$3: NAC intervention does not result in a significant convergence of mRNA expression levels (SOD1, CAT, GPX1, GCLC) toward the healthy biological baseline or a significant shift in the NFE2L2:RELA transcriptional ratio compared to the placebo group.

$H_0$4: There is no significant positive correlation or predictive lead-lag relationship between early mRNA expression of antioxidant genes and their corresponding biochemical enzyme activities.

$H_0$5: Transcriptional levels (mRNA) of NFE2L2 and GPX1 at 24 hours are not significantly more sensitive as early indicators of clinical recovery than traditional biochemical enzyme assays.

### Materials and Methods

#### Study Design and Organizational Structure

This study is a multicentre, prospective, longitudinal, double-blind, placebo-controlled randomised controlled trial (RCT) incorporating a nested molecular and biochemical sub-study. The study utilises a three-arm parallel framework to evaluate the clinical efficacy and molecular mechanisms of NAC relative to both a placebo and a healthy biological baseline:

- **Group A (Experimental Intervention Arm):** Asphyxiated neonates randomised to receive standard supportive care plus intravenous N-acetylcysteine (25 mg/kg/dose every 12 hours for 6 doses).
- **Group B (Placebo Comparator Arm):** Asphyxiated neonates randomised to receive standard supportive care plus an equivalent volume of intravenous normal saline placebo every 12 hours for 6 doses.

- **Group C (Healthy Control Baseline Arm):** Term neonates with normal APGAR scores born to mothers with uncomplicated pregnancies, enrolled to establish local molecular and biochemical baselines at birth (cord blood) and 24 hours of life.

Clinical implementation, patient recruitment, neuroimaging, point-of-care safety surveillance, and longitudinal plasma redox biomarker assays (GSH, MDA, SOD, CAT, GPx, NRF2, and NF-κB) across the six participating centres are overseen by the multidisciplinary clinical trial team. The deferred ancillary molecular sub-study evaluating whole-blood mRNA transcriptional profiling (RT-qPCR on archived DNA/RNA Shield specimens) is directed by the Principal Investigator in collaboration with biochemistry and molecular biology investigators and will commence laboratory RNA analysis only after receipt of formal supplementary ethical approval.

#### Study Setting and Participating Centres

The study sites comprise six hospitals within Ogun State, Nigeria: Babcock University Teaching Hospital, Ilishan-Remo (BUTH); Olabisi Onabanjo University Teaching Hospital, Sagamu (OOUTH); and Federal Medical Centre, Abeokuta (FMC), which are tertiary healthcare centres; Sacred Heart Hospital, Abeokuta (SHH), a secondary faith-based hospital providing specialised obstetric, perinatal, and neonatal care; Oba Ademola Maternity Hospital, Abeokuta (OAM), which provides specialised high-volume obstetric care; and Ogun State Hospital, Abeokuta (SHA), which provides specialised perinatal and neonatal care. Historically, BUTH, OOUTH, FMC, SHH, OAM SHA record annual delivery rates of 360, 777, 790, and 1,287, 891 and 1,676 respectively. All centralised biochemical and molecular analyses will be conducted at the Department of Biochemistry Laboratory and the Molecular Biology Laboratory at Babcock University / Babcock University Teaching Hospital, Ilishan-Remo.

#### Study Population and Eligibility Criteria

##### *Inclusion Criteria for Asphyxiated Neonates (Groups A and B)*

- Inborn term neonates with estimated gestational age (EGA) between 37 and 42 completed weeks.
- Birth weight $\geq 2500$ g.
- Clinical and biochemical diagnosis of perinatal asphyxia defined by satisfying at least two of the following three parameters: (i) 5-minute Apgar score $\leq 5$ ($< 6$); (ii) requirement for positive-pressure ventilation (PPV) for $\geq 2$ minutes at birth; or (iii) umbilical cord or early arterial blood gas analysis (within the first hour of life) showing pH $\leq 7.00$, Base Excess $\leq -12$ mmol/L (Base Deficit $\geq 12$ mmol/L), or Lactate $> 10.0$ mmol/L.

##### *Inclusion Criteria for Non-Asphyxiated Healthy Controls (Group C)*

- Inborn term neonates with EGA $\geq 37$ weeks and birth weight $\geq 2500$ g.
- Normal vigour at birth with APGAR scores $\geq 7$ at both 1 and 5 minutes.
- Born to mothers with uncomplicated pregnancies (no history of pre-eclampsia, gestational diabetes, antepartum haemorrhage, or chronic maternal infections).

##### *Exclusion Criteria*

- A neonate whose mother has clinical chorioamnionitis (defined as maternal fever $\geq 38.0$°C in the presence of rupture of membranes plus at least two clinical findings: uterine tenderness, maternal leucocytosis $> 15,000$ cells/$mm^3$, foetal tachycardia $> 160$ bpm, or malodourous amniotic fluid).
- Evidence of early-onset neonatal sepsis or maternal TORCH infections.
- Peripartum maternal use of systemic antioxidants, high-dose Vitamin C or Vitamin E, or chronic corticosteroids.
- Family history of inherited bleeding disorders.
- Glucose-6-phosphate dehydrogenase (G6PD) deficiency demonstrated on point-of-care cord blood screening prior to recruitment.
- Baseline coagulopathy (prolonged prothrombin time $> 18$ seconds) or profound refractory hypotension (mean arterial blood pressure $< 40$ mmHg) prior to administration of the first study dose at 4–6 hours of life.

- Presence of major congenital malformations, chromosomal abnormalities (e.g., Trisomy 21), or dysmorphic features suggestive of a genetic syndrome.
- Meconium aspiration syndrome.

##### *Withdrawal Criteria*

- Withdrawal of parental informed consent at any point during the study.
- Development of refractory hypotension (MABP < 40 mmHg unresponsive to two normal saline boluses of 20 mL/kg) or prolonged prothrombin time (PT > 18 seconds) during the treatment window, or any severe adverse reaction as determined by the clinical care team, but sampling will continue till the 120-hour timeline and follow up till 1 month.
- Transfer of the neonate to a non-participating healthcare facility before completion of the 120-hour acute sampling timeline.

#### Sample Size and Power Calculation

The initial single-timepoint sample size target was 27 neonates per arm based on published magnetic resonance spectroscopy brain glutathione replenishment data [30], incorporating a 22% attrition buffer for planned 6- and 9-month neurodevelopmental follow-up using the Ibadan Simplified Developmental Scale. Following a blinded midterm sample-size re-estimation incorporating empirical within-subject longitudinal correlation ($\rho$) across the four repeated biochemical sampling timepoints (0, 24, 72, and 120 h for reduced glutathione and glutathione peroxidase), the finalised protocol and Pan African Clinical Trial Registry entry (PACTR202409657658949) specified a target of 14 neonates per randomised arm (28 total across NAC and placebo). During the initial Seed grant reporting window (March–November 2026), active screening closed on a pre-planned administrative milestone at 10 randomised asphyxiated neonates and 52 enrolled healthy controls (51 assayed) to inform an expanded statewide Proof-of-Concept scale-up trial.

#### Participant Timeline (SPIRIT Schedule of Events)

The consolidated participant timeline detailing enrolment, intervention dosing, bedside clinical monitoring, neuroimaging, and serial blood sampling for biochemical and transcriptional assays across the study window is presented in Figure 1.

| Study Procedures / Assessments | Birth (0h) | 1–4h | 4–6h | 24h | 72h | 120h | Day 8-14 | Month 1 |
| --- | --- | --- | --- | --- | --- | --- | --- | --- |
| **Eligibility Screening & Parental Informed Consent** | X | X | | | | | | |
| **Perinatal & Anthropometric Baseline Data** | X | | | | | | | |
| **Double-Clamped Cord Blood Gas (pH, BE, Lactate) & G6PD** | X | | | | | | | |
| **Baseline Blood Pressure & Prothrombin Time (PT) Screen** | | X | | | | | | |
| **Central Randomisation & Pharmacy Allocation (Groups A & B)** | | X | | | | | | |
| **Study Infusion: IV NAC (25 mg/kg) or Placebo (q12h × 6 doses)** | | | X* | X* | X* | | | |
| **Standard Supportive NICU Care (IV fluids, phenobarbitone)** | | X | X | X | X | X | X | |
| **Vital Signs Monitoring (MABP, HR, SpO2, RR every 4 hours)** | | | X | X | X | X | | |
| **Serial Coagulation Monitoring (Prothrombin Time via CoaguChek)** | X (1h) | | | X | X | X | | |
| **Daily Clinical Neurological Staging (Thompson Score)** | | | | X | X | X | X | |
| **Transfontanelle Ultrasonography (TfUSS)** | | | | | X (Day 3) | | X | X |
| **Brain Magnetic Resonance Imaging (MRI)** | | | | | | | X** | |
| **Plasma Blood Draw: Systemic ROS (MDA) & GSH** | X*** | | | X*** | X | X | | |

| Study Procedures / Assessments | Birth (0h) | 1–4h | 4–6h | 24h | 72h | 120h | Day 8-14 | Month 1 |
| --- | --- | --- | --- | --- | --- | --- | --- | --- |
| **Plasma Blood Draw: Enzyme Activity (SOD, CAT, GPX)** | X*** | | | X*** | X | X | | |
| **ELISA Blood Draw: Regulatory Proteins (NRF2, Phospho-NF-κB)** | X*** | | | X*** | X | X | | |
| **DNA/RNA Shield Blood Draw: RT-qPCR (*SOD1, CAT, GPX1, GCLC, NFE2L2, RELA*)** | X*** | | | X*** | X | X | | |

**Figure 1 Notes:** *Study drug infusions (6 doses total) are administered every 12 hours starting at 4–6 hours of life (approx. 4h, 16h, 28h, 40h, 52h, and 64h). **Brain MRI is performed on Day 8 of life (or between Days 8 and 14 once clinically stable for transport). ***Healthy Control neonates (Group C) undergo blood sampling only at Birth (cord blood) and 24 hours of life to establish normal biological baselines.

##### Recruitment, Randomisation, Allocation Concealment, and Blinding

Written informed consent with detailed verbal and written explanation will be obtained from mothers (or fathers/legal guardians) of eligible newborns prior to enrolment. Asphyxiated neonates will be recruited consecutively from the delivery rooms, obstetric theatres, and neonatal intensive care units (NICUs) of the participating hospitals, while healthy controls will be recruited via purposive sampling from the delivery rooms.

Asphyxiated babies who meet all selection criteria will be randomised into Group A (NAC) or Group B (Placebo) in a 1:1 ratio using a computer-generated block randomisation sequence with variable block sizes of 4 and 6. Allocation concealment will be managed centrally by a designated team member who does not participate in clinical care within the NICU. When an eligible neonate is recruited, the site research assistant will telephone the central allocator, who will then directly notify the hospital pharmacist at the managing centre of the assigned category (NAC or Placebo). The hospital pharmacist will prepare the interventional product (IP) in identical, unlabelled infusion syringes coded only with the participant's study identification number and document the allocation in a locked pharmacy log.

Each reconstituted NAC preparation remains stable for 24 hours. Because the IP is administered 12-hourly for a total of 6 doses, the first reconstituted preparation will supply the first 3 doses, after which a second freshly reconstituted preparation in the assigned category will be dispensed by the pharmacist for the remaining 3 doses. The attending neonatologists, resident doctors, medical officers, NICU/nursery nurses administering the infusions, radiologists interpreting the neuroimaging, and the biochemists and molecular biologists assaying the blood samples will all remain strictly blinded to the treatment allocation throughout the trial.

##### Intervention Protocol and Clinical Monitoring

Prior to administering the first study dose at 4 to 6 hours of life, baseline mean arterial blood pressure (MABP) and point-of-care prothrombin time (PT) will be measured to confirm haemodynamic and coagulation eligibility. Neonates in Group A will receive intravenous N-acetylcysteine at a dose of 25 mg/kg diluted in compatible intravenous fluid and infused slowly over 60 minutes every 12 hours for 6 consecutive doses. Neonates in Group B will receive an equivalent volume of intravenous normal saline (0.9% NaCl) infused over 60 minutes every 12 hours for 6 doses. Both groups will receive uniform, standardised supportive care for perinatal asphyxia across all participating centres, including intravenous fluid therapy, anticonvulsant therapy (intravenous phenobarbitone for clinical seizures), respiratory support, correction of metabolic derangements, and graded enteral feeding.

Clinical monitoring will be conducted 4-hourly until 120 hours of life (and daily thereafter until discharge), documenting MABP, pulse rate, peripheral oxygen saturation (SpO2), and respiratory rate using multiparameter cardiac monitors stationed at each research site. Anthropometric parameters (weight, length, and occipitofrontal head circumference [OFC]) will be measured at enrolment, with weight recorded daily and length and OFC measured weekly until discharge. Across all six participating hospitals, clinical and laboratory parameters are captured prospectively using a standardised electronic Case Report Form (eCRF; S1 Appendix) deployed on REDCap (Research Electronic Data Capture) with automated branching logic and real-time eligibility validation.

Neurological recovery will be evaluated daily from Day 1 through Day 10 (or discharge) using the standardised Thompson Encephalopathy Scoring system [37] (S2 Appendix). Cranial ultrasonography (Transfontanelle scan) will be performed on Day 3, Day 8, and at 1 month of life to evaluate cerebral oedema, ventricular size, anterior cerebral artery resistive Index, and parenchymal echogenicity. Brain Magnetic Resonance Imaging (MRI) will be performed on Day 8 of life (or within the second week of life) to assess deep grey matter, basal ganglia, internal capsule, and cortical injury.

#### Sample Collection, Stabilisation, and Ultra-Low Temperature Cold-Chain Management

##### *Blood Sampling Schedule and Volume Limits*

Strict neonatal blood volume safety limits will be observed, ensuring total blood drawn does not exceed 1% to 3% of the infant's total circulating blood volume within any 24-hour period. Peripheral blood (3-4 mL total per time point) will be collected at four time points for asphyxiated neonates in Groups A and B (umbilical cord blood at 0 hour, and peripheral venepuncture at 24 hours, 72 hours, and 120 hours of life) and at two time points for healthy control neonates in Group C (umbilical cord blood at 0 hour and peripheral venepuncture at 24 hours of life). The first set of samples will be drawn from the placental side of the clamped umbilical cord – 1 ml into the EDTA bottle containing DNA/RNA Shield and 3 mls into the Lithium heparin bottle. Immediately after gentle mixture, 1 ml will be collected from the lithium heparin sample into a 2ml syringe, and have all air expelled and capped. Within 20 minutes of delivery, this syringe sample will be analysed on the EDAN® i15 point-of-care blood gas analyser (for pH, Base Excess, and Lactate) and the Standard® G6PD point-of-care analyser to confirm normal G6PD status.

- **Biochemical Plasma Fraction:** At each scheduled sampling point, 2 mL of blood placed into a lithium heparin tube will be centrifuged immediately at 3,000 rpm for 10 minutes. The separated plasma will be aliquoted into cryovials for immediate freezing at -20°C.
- **Molecular Transcriptome Fraction:** At each scheduled sampling point, 1 mL of whole blood will be transferred immediately into an EDTA tube pre-treated with 1 mL of DNA/RNA Shield™ (Zymo Research) to lyse cells, inactivate nucleases, and stabilise the mRNA transcriptome immediately at the bedside, alongside peripheral blood mononuclear cell (PBMC) nuclear extraction aliquots.
- **Coagulation Monitoring:** A capillary heel-prick blood drop will be analysed within the first hour of life (pre-dose screening) and subsequently at 24 hours, 72 hours, and 120 hours of life using the Roche® CoaguChek XS / Pro II point-of-care PT/INR meter (equipped with internal quality controls) under the supervision of the Consultant Haematologist.

##### *Ultra-Low Temperature (ULT) Cold-Chain and Dry Ice Transport Protocol*

To preserve the biochemical and molecular integrity of highly thermolabile oxidative stress biomarkers (MDA and GSH), antioxidant enzymes (CAT, SOD, GPX), protein modulators (NRF2 and NF-κB), and stabilised mRNA transcripts, a strict ultra-low temperature cold-chain protocol will be uniformly applied across all six study sites:

1. **Site-Level Interim Stabilisation (-20°C):** All separated plasma aliquots and DNA/RNA Shield-stabilised blood samples will be immediately banked in site freezers at -20°C to halt proteolytic decay and lipid peroxidation.
2. **Passive Dry Ice Vitrification Transport (-78.5°C): At scheduled intervals, samples stored at -20°C will be retrieved from peripheral sites for transfer to the central -80°C Ultra-Low Temperature (ULT) mechanical freezer at Babcock University. Transport will utilise a passive Dry Ice (-78.5°C) methodology inside heavy-duty, high-retention heavy-duty polyurethane Igloo® dry-ice coolers provisioned with 10 to 12 kg of solid carbon dioxide (dry ice pellets). Transferring aliquoted cryoboxes directly from -20°C site freezers into the dry ice matrix induces an immediate thermal drop to -78.5°C, vitrifying the samples and preventing mechanical shearing of tertiary protein structures caused by freeze-thaw-refreeze cycles.**
3. **Continuous Digital Temperature Auditing:** To provide a verifiable quality-assurance audit trail, transit temperatures will be continuously logged at 5-minute intervals using a LogTag® TRIL-8 Ultra-Low Temperature digital data logger placed directly adjacent to the sample cryoboxes inside the dry ice matrix. The upper limit alarm will be set at -60°C to flag any sublimation events or temperature excursions. Time-temperature graphs will be downloaded and archived after every transfer prior to seamless deposition into the -80°C ULT freezer at BUTH/BU Central laboratory.

#### Laboratory Analytical Procedures

All biochemical and molecular assays will be performed in duplicate at the Department of Biochemistry Laboratory and the BUTH Molecular Biology Laboratory by blinded investigators, with optical absorbance read on a calibrated microplate reader / UV-Vis spectrophotometer. Standardized commercial assay kits (Elabscience®) alongside validated classical spectrophotometric reference protocols will be utilised to ensure analytical robustness.

> **Seed-Phase Implementation & Assay Method Note: While classical reference spectrophotometric methods (Ohkawa et al., McCord and Fridovich, Aebi, and Moin) and PBMC nuclear/phospho-RELA extraction options are documented below as part of the master protocol specification, the centralised Seed-phase plasma batch assays (N = 120 unique quality-controlled clinical specimens across Batches 1 and 2) were executed uniformly on cell-free plasma using standardised commercial microplate kits and validated Beer–Lambert methods: heated 65°C TBARS/Beer–Lambert Total MDA (primary; room-temperature Free MDA exploratory), Ellman DTNB Reduced GSH, WST-1 inhibition Total SOD, ammonium molybdate Catalase, Elabscience® plate-calibrated colorimetric GPx (Batch 1 ×460.0; Batch 2 ×383.33 U/mL per net ΔOD), and plasma human sandwich ELISAs for NFE2L2 (NRF2) and NF-κB (RELA), with each specimen corrected by its individual bench dilution factor. Full batch-specific plate constants and duplicate CV% QC rules are retained in the institutional Trial Master File.**

##### *1. Quantification of Systemic ROS / Lipid Peroxidation (Malondialdehyde - MDA)*

Systemic ROS-induced lipid peroxidation will be quantified by measuring malondialdehyde (MDA) via the Thiobarbituric Acid Reactive Substances (TBARS) method according to Ohkawa et al. [38]. Principle: One molecule of MDA reacts with two molecules of 2-thiobarbituric acid (TBA) via a Knoevenagel-type condensation under acidic and high-temperature conditions to yield a pink chromophore with maximal absorbance at 532 nm. Procedure: Exactly 100 µL of plasma will be mixed with 100 µL of 0.1 M sodium phosphate buffer (pH 8.0) and 100 µL of 24% trichloroacetic acid (TCA). The mixture will be incubated at room temperature for 10 minutes and centrifuged at 2,000 × g for 20 minutes. Subsequently, 200 µL of the supernatant will be added to 50 µL of 0.33% 2-thiobarbituric acid prepared in 20% acetic acid and boiled at 95°C for 60 minutes. After cooling to room temperature, absorbance will be read at 532 nm and MDA concentrations expressed in nmol/mL.

##### *2. Non-Enzymatic Antioxidant Capacity (Reduced Glutathione - GSH)*

Plasma reduced glutathione (GSH) will be determined spectrophotometrically using Ellman's reagent [5,5'-dithiobis-(2-nitrobenzoic acid) (DTNB)] according to the methods of Ellman [39], Beutler and Kelly [40], and the enzymatic recycling protocol of Rahman et al. [41]. Principle: DTNB reacts rapidly with free sulfhydryl (-SH) groups of GSH to cleave the disulfide bond and yield 5-thio-2-nitrobenzoic acid (TNB), a stable yellow chromophore measurable at 412–415 nm whose absorbance intensity is directly proportional to GSH concentration (with oxidized GSSG reducible via glutathione reductase and NADPH). Procedure: A 150 µL plasma aliquot will be deproteinised by precipitating with an equal volume (150 µL) of 10% TCA and centrifuging at 2,000 rpm for 10 minutes at 25°C. In a 96-well plate (or cuvette), 80–200 µL of the clear supernatant will be reacted with 40–100 µL of DTNB reagent (0.5–10 mM) and 200–400 µL of 0.2 M sodium phosphate buffer (pH 7.8–8.0). After incubation at 25°C for 5–15 minutes, absorbance will be read at 412–415 nm against a reagent blank, and GSH concentrations (µmol/L) will be extrapolated from a standard GSH calibration curve.

##### *3. Functional Enzymatic Antioxidant Profile: Superoxide Dismutase (SOD)*

Superoxide dismutase activity will be assayed spectrophotometrically based on the inhibition of radical-mediated autoxidation as described by McCord and Fridovich [42] and modified by Kakkar et al. [43]. In the pyrogallol autoxidation system [42], 50 µL of plasma is added to 75 mM Tris-HCl buffer (pH 8.2), 30 mM EDTA, and 2 mM pyrogallol, tracking the increase in absorbance at 420 nm over 3 minutes (where 1 unit of SOD activity corresponds to 50% inhibition of the rate of pyrogallol autoxidation, calculated as $\% \text{ Inhibition} = 100 - [(\Delta A/\text{min substrate} / \Delta A/\text{min blank}) \times 100]$). In the 6-hydroxydopamine (6-HD) microplate protocol [43], 170 µL of 0.1 mM diethylenetriaminepentaacetic acid (DETAPAC) and 15 µL of sample are plated in a 96-well plate, followed immediately by 15 µL of 1.6 mM 6-HD with gentle mixing, reading absorbance at 492 nm for 3 minutes at 1-minute intervals. SOD activity will be expressed in Units/mg protein (or U/mL).

##### *4. Functional Enzymatic Antioxidant Profile: Catalase (CAT)*

Catalase activity will be determined spectrophotometrically by monitoring the rate of hydrogen peroxide ($H_2O_2$) decomposition using the ultraviolet direct kinetic method of Aebi [44] and the ammonium molybdate colorimetric method of Hadwan and Abed [45]. In the direct UV protocol [44], 50 µL of plasma is added to 450 µL of 0.1 M phosphate buffer (pH 7.4) and 500 µL of 20 mM $H_2O_2$ in a quartz cuvette; the decrease in absorbance at 240 nm is tracked over 1 minute, and CAT activity is calculated using the molar extinction coefficient of $H_2O_2$ (43.6 $M^{-1}cm^{-1}$), where 1 unit equals 1 mmol $H_2O_2$ consumed/min/mg protein (Units/mL = [ΔA/min × dilution × total volume] / [sample volume × 0.0436]). In the molybdate stop-reaction protocol [45], 100 µL of plasma is incubated at 37°C with 1000 µL of 65 µM $H_2O_2$ in 6.0 mM sodium phosphate buffer (pH 7.4) for 2 minutes; the reaction is halted by adding 4000 µL of 32.4 mM ammonium molybdate, and the yellowish molybdate-$H_2O_2$ complex is measured at 347 nm against a reagent blank.

##### *5. Functional Enzymatic Antioxidant Profile: Glutathione Peroxidase (GPX)*

Glutathione peroxidase activity will be determined spectrophotometrically by measuring the coupled rate of NADPH oxidation at 340 nm in the presence of glutathione reductase and cumene hydroperoxide, alongside the DTNB-coupled t-butylhydroperoxide method of Moin [46]. In the coupled NADPH oxidation assay, GSH is oxidised by cumene hydroperoxide under GPX catalysis, and oxidised glutathione (GSSG) is continuously converted back to GSH by glutathione reductase with concomitant oxidation of NADPH to NADP+. Exactly 20 µL of diluted sample is mixed with 1 mL of reconstituted GPX assay buffer and 40 µL of cumene hydroperoxide solution; the decrease in absorbance at 340 nm is recorded at 1, 2, and 3 minutes against a distilled water blank, and GPX activity (U/L) is calculated as 8412 × ΔA340nm/minute. In the Moin protocol [46], the reaction mixture containing 0.8 mL of 0.1 M Tris-HCl (with 12 mM sodium azide and 6 mM EDTA, pH 8.9), 0.2 mL sample, 0.1 mL of 0.01 M DTNB, 1.0 mL of 20 mM t-butylhydroperoxide, and 0.1 mL of 4.8 mM GSH is monitored for decrease in absorbance at 412 nm.

##### *6. Quantitative Determination of Redox Switch Proteins (NRF2 and NF-κB)*

The regulatory switch proteins NRF2 and NF-κB will be quantified using high-sensitivity sandwich Enzyme-Linked Immunosorbent Assay (ELISA) kits (Elabscience®). For NRF2, nuclear protein fractions extracted from isolated peripheral blood mononuclear cells (PBMCs) using a commercial nuclear extraction kit (alongside plasma fractions) will be assayed to quantify active nuclear translocation. For NF-κB, an ELISA specific to the activated phosphorylated p65 subunit (phospho-RELA) will be utilised.

##### *7. Molecular Transcriptional Analysis (RNA Extraction, cDNA Synthesis, and RT-qPCR)*

a. **RNA Extraction and Quality Control:** Total RNA will be isolated from the DNA/RNA Shield- stabilised whole blood samples using the RNeasy® Mini Kit (Qiagen) in strict accordance with the manufacturer's protocol. RNA purity and concentration will be verified via UV spectrophotometry by determining the A260/A280 absorbance ratio (target ratio 1.8–2.1).

b. **cDNA Synthesis:** First-strand complementary DNA (cDNA) will be synthesised via reverse transcription of exactly 1 µg of total purified RNA using the High-Capacity cDNA Reverse Transcription Kit with random hexamer primers.

c. **qPCR Amplification:** Real-time quantitative PCR (qPCR) will be performed using SYBR Green / TaqMan master mix chemistry to quantify relative mRNA transcript levels of the four downstream antioxidant target genes (SOD1, CAT, GPX1, and GCLC) and the two master transcriptional regulators (NFE2L2 and RELA). All reactions will be run in duplicate with no-template controls.

d. **Internal Normalisation and Relative Quantification:** The geometric mean of Glyceraldehyde-3-phosphate dehydrogenase (GAPDH) and β-actin (ACTB) will be used for internal reference normalisation. Relative mRNA fold-changes will be calculated using the comparative threshold cycle ($2^{-\Delta\Delta Ct}$) Livak method, utilising the mean value of the Healthy Control cohort (Group C) at 24 hours as the biological calibrator (baseline expression = 1.0).

### Adverse Events Action Plan and Safety Monitoring

##### *Bedside Adverse Events Action Plan*

Any neonate who develops refractory hypotension (defined as mean arterial blood pressure $< 40$ mmHg that is unresponsive to two intravenous boluses of 20 mL/kg of 0.9% normal saline) or coagulopathy (prolonged prothrombin time $> 18$ seconds) will be immediately discontinued from further doses of NAC or placebo. At that point, the emergency randomisation code for that participant will be broken depending on the severity of the adverse event, by the central allocator/pharmacist to guide definitive clinical management. Refractory hypotension will be managed according to unit protocols with intravenous fluids and vasoactive/haemodynamic support, while prolonged PT ($> 18$ seconds) or clinical bleeding will be treated immediately with Fresh Frozen Plasma (FFP) transfusion and Vitamin $K_1$. Pre-drawn emergency resuscitation kits containing adrenaline and hydrocortisone will be kept at the bedside prior to every infusion of NAC or placebo, and screened Fresh Frozen Plasma will be maintained on standby at the blood banks of the inpatient managing centres (BUTH, SHH, FMC, OOUTH, and SHA).

##### Safety Oversight and Interim Analysis Justification

Given the modest sample size (14 neonates per randomised arm; 28 total across NAC and placebo, 42 across the three arms), the brief 72-hour interventional dosing window, the 1-month clinical follow-up duration, and the established clinical safety profile of intravenous N-acetylcysteine in human neonates, a formal independent Data Safety and Monitoring Board (DSMB) and unblinded statistical interim efficacy analysis will not be constituted. Moreover, all biochemical, ELISA, and RT-qPCR molecular assays are designed to be executed in centralised batches following -80°C archiving to eliminate inter-assay batch variance. Participant safety and adverse events are monitored continuously in real time by the Principal Investigator and the site clinical leads across the six participating hospitals, with mandatory reporting of any serious adverse events (SAEs) to the overseeing institutional Health Research Ethics Committees (HRECs) and enforcement of the strict individual-level bedside stopping rules (immediate discontinuation for refractory hypotension with MABP $< 40$ mmHg or prolonged prothrombin time $> 18$ seconds).

### Data Management and Statistical Analysis Plan

All clinical, radiological, biochemical, and molecular data will be captured and managed using REDCap (Research Electronic Data Capture) electronic case report forms hosted on a secure, password-protected server with role-based user access, automated range and branching logic validation checks, real-time audit trails, and de-identified unique alphanumeric study codes (e.g., BUTH-NP01-A). Following data cleaning and database lock, de-identified datasets will be exported from REDCap into IBM SPSS Statistics (version 31.0) and R-Studio for statistical analysis on an intention-to-treat (ITT) and per-protocol basis. Continuous variables will be evaluated for normality using the Shapiro-Wilk test. Normally distributed data will be summarised as means ± standard deviations (SD), whereas skewed data will be summarised as medians with interquartile ranges (IQR) and log-transformed prior to parametric modelling. Categorical variables will be summarised as frequencies and proportions.

1. **Primary Clinical and Safety Endpoints:** Proportions of survival to discharge and the incidence of adverse events (prolonged PT $> 18$s or refractory hypotension) will be compared between Group A (NAC) and Group B (Placebo) using the Pearson Chi-Square ($\chi^2$) test or Fisher's Exact test (calculating Relative Risk [RR] and Number Needed to Treat [NNT] with 95% confidence intervals). Duration to clinical neurological recovery (days to Thompson score normalisation) and neuroimaging severity scores (TFUSS and Day 8 Brain MRI) will be compared between Groups A and B using the independent Student's t-test or Mann-Whitney U test (supplemented by Kaplan-Meier time-to-recovery survival curves and log-rank testing).

2. **Baseline Oxidative and Transcriptional Comparisons (0h and 24h):** To establish the initial degree of oxidative stress and transcriptional deviation, baseline and 24-hour biomarker and mRNA levels across all three study arms (Group A: NAC, Group B: Placebo, and Group C: Healthy Controls) will be compared using One-Way Analysis of Variance (ANOVA) or the Kruskal-Wallis test, followed by Tukey's Honestly Significant Difference (HSD) or Dunn's post-hoc test.

3. **Longitudinal Mixed-Effects Modelling (0h to 120h):** To evaluate the longitudinal efficacy of NAC across all four sampling time points (Cord, 24h, 72h, and 120h), a Linear Mixed-Effects (LME) model (alongside Repeated-Measures

ANOVA) will be fitted for each biochemical marker (MDA, GSH, SOD, CAT, GPX, NRF2, NF-κB) and relative mRNA transcript (SOD1, CAT, GPX1, GCLC, NFE2L2, RELA). The LME model will specify 'Group (NAC, Placebo, Healthy)', 'Time', and the 'Group × Time' interaction as fixed effects, with a random intercept assigned to each neonate to account for inter-individual biological variability and within-subject serial correlation. The LME framework allows full utilisation of all observations without discarding the Healthy Control cohort (sampled at 0h and 24h). Significant Group × Time interactions will be followed by Tukey's HSD or Bonferroni-adjusted post-hoc contrasts to pinpoint the exact time points where NAC diverges from placebo and converges toward the healthy baseline (1.0).

4. **Redox Switch Ratio and Cross-Lagged Lead-Lag Analysis:** A derived NFE2L2:RELA transcriptional ratio and nuclear NRF2:phospho-NF-κB protein ratio will be computed at each time point to quantify the molecular shift from a pro-inflammatory state to a pro-survival state. Pearson or Spearman rank correlation coefficients will assess concurrent relationships between mRNA fold-changes and corresponding enzyme activities. Cross-lagged panel analysis will test the temporal lead-lag hypothesis—specifically whether changes in mRNA expression at earlier time points (e.g., 24h) statistically predict subsequent changes in functional enzyme activity and GSH restoration at later time points (72h and 120h).

5. **Predictive Sensitivity (ROC) and Canonical Correlation Modelling:** Receiver Operating Characteristic (ROC) curves and Area Under the Curve (AUC) values (with Youden's J index) will be computed to compare the diagnostic and prognostic sensitivity of early transcriptional markers (such as 24h NFE2L2 and GPX1 mRNA expression) against traditional biochemical enzyme assays in predicting favourable clinical recovery trajectories (Thompson score normalisation and normal Day 8 MRI). Finally, Canonical Correlation Analysis (CCA) will evaluate the global multivariate relationship between the 6-gene transcriptional profile and the 7-parameter biochemical/ROS profile. Across all analyses, statistical significance is defined as a two-tailed $p < 0.05$.

#### Study Limitations and Mitigation Strategies

- **Limited Neonatal Blood Volume:** Strict adherence to drawing no more than 1%–3% of circulating blood volume per 24 hours is maintained, and high-sensitivity microplate and multiplex qPCR protocols have been selected to maximise analytical yield from micro-volumes.
- **Rapid mRNA Degradation and Erratic Power Supply:** Whole blood for transcriptomics is stabilised at the bedside in DNA/RNA Shield™ (preserving RNA integrity at ambient temperatures), while plasma for thermolabile biomarkers is vitrified during inter-hospital transit at -78.5°C in dry ice Igloo® coolers monitored by LogTag® TRIL-8 digital loggers before deposition at -80°C.
- **Inter-Individual Biological Variability and Attrition:** The Linear Mixed-Effects (LME) model incorporates a subject-specific random intercept to control for baseline inter-individual biological variation across repeated measurements, and the finalised longitudinal sample-size target (14 neonates per randomised arm; 28 total across NAC and placebo, 42 across the three arms) supersedes the initial single-timepoint target (27 per arm, which included a 22% attrition buffer) following blinded midterm correlation re-estimation.

#### Ethical Considerations and Dissemination Plan

Ethical approval for the multicentre clinical trial and plasma oxidative-biomarker profiling has been obtained from the Ogun State Health Research Ethics Committee (OGHREC/467/2025/931/APP; effective 9 February 2026 to 8 February 2027, providing statewide ethical coverage across all six participating hospitals in Ogun State) in addition to site-specific institutional Health Research Ethics Committees: Babcock University Health Research Ethics Committee (BUHREC 007/25NB), Olabisi Onabanjo University Teaching Hospital HREC (OOUTH/HREC/04/0015/E259/2025AP), Federal Medical Centre Abeokuta HREC (FMCA/470/HREC/01/2025/76), and Sacred Heart Hospital HREC (SHH/EC/EA/01/04/25); formal institutional annual renewal certificates for BUTH, FMCA, and SHH are concurrently in process alongside active statewide OGHREC coverage. Separate supplementary ethical approval is being obtained specifically for the deferred ancillary RT-qPCR molecular transcriptomics sub-study; no RNA extraction or RT-qPCR assays have been performed pending formal receipt of that supplementary approval. The trial is registered prospectively with the Pan African Clinical Trial Registry (PACTR202409657658949).

Because neonates are a vulnerable population unable to consent for themselves, written proxy informed consent is mandatory from parents or legal guardians after thorough verbal and written explanation (S3 & S4 Appendices). Participant confidentiality is strictly safeguarded by entering all trial data under de-identified study codes within the encrypted, role-restricted REDCap database, with master linkage logs accessible only to the Principal Investigator and designated site leads. Parents are free to withdraw their infant at any point without affecting standard medical care. The informed consent document includes an optional check-box requesting permission to re-contact families for a separate long-term neurodevelopmental follow-up study up to 18 months of age. All participants incur zero costs for trial medications, blood assays, cranial ultrasounds, or Brain MRI scans, and families are compensated for transportation expenses for the Day 8 MRI and 1-month follow-up visit.

Findings from the study analyses will be shared with the overseeing HRECs, presented at Babcock University and national/international paediatric conferences (including the Paediatric Association of Nigeria Conference [PANConf] and Nigerian Society of Neonatal Medicine [NISONM]), published in peer-reviewed open-access journals, and presented at a collaborative stakeholder workshop with the Federal and State Ministries of Health to inform clinical practice guideline updates for perinatal asphyxia in resource-limited settings.

#### Study Status and Timeline

**(A) Participant recruitment:** Participant recruitment for the initial Seed phase across the six participating hospitals in Ogun State commenced on 16 March 2026. The final asphyxiated neonate was enrolled on 1 October 2026, the final healthy control neonate was enrolled on 29 October 2026, and active screening for the Seed phase closed on 10 November 2026 (prior to reaching the full calculated sample size of asphyxiated neonates due to scheduled Seed-grant reporting timelines). Findings from this completed Seed phase ($N = 10$ randomised asphyxiated neonates; $N = 51$ assayed healthy controls) serve as a formal bridge to an expanded statewide Proof-of-Concept (POC) scale-up trial under an amended protocol.

**(B) Data collection completion:** Scheduled 1-month acute clinical and neuroimaging follow-up for the Seed-phase cohort concluded on 1 November 2026, and all Seed-phase plasma biochemical assays (GSH, MDA, T-SOD, Catalase, GPx, NFE2L2/NRF2, and NF-κB/RELA) have been completed, audited, and locked (Master Dataset v14). Two follow-on domains remain deferred/ongoing: (i) optional extended longitudinal neurodevelopmental follow-up for families who consented to future contact, and (ii) batched RT-qPCR transcriptional profiling on archived −80°C DNA/RNA Shield whole-blood biospecimens, which have not yet been assayed and will proceed only after formal supplementary ethical approval is issued.

**(C) Seed-phase archival & unblinding status (November 2026):** Seed-phase clinical, quantitative neuroimaging, and 7-analyte plasma biochemical datasets underwent full quality-control auditing and database lock (v14) and were unblinded in November 2026 to meet Grand Challenges Nigeria reporting timelines and support two companion peer-reviewed manuscripts (Article 1: Clinical Pilot RCT & Neuroimaging; Article 2: Normative Redox Profiles & NAC Pharmacodynamics). Results from the deferred RT-qPCR molecular sub-study and extended neurodevelopmental tracking are anticipated following supplementary ethical clearance and laboratory completion.

#### Companion Archival Documents (Zenodo Open-Access Deposit)

**1.** Unified Data Collection Proforma (S1_Unified_Data_Collection_Proforma.docx) — Blank clinical and laboratory eCRF template deployed in REDCap.

**2.** Thompson Encephalopathy Scoring Chart (S2_Thompson_Scoring_Chart.docx) — Standardised 9-domain daily HIE clinical staging chart.

**3.** Informed Consent Form — Intervention & Placebo Arms (S3_Informed_Consent_Form_Intervention_Placebo_Scrubbed.docx; personal contact numbers redacted for public archiving).

**4.** Informed Consent Form — Healthy Control Arm (S4_Informed_Consent_Form_Healthy_Control_Scrubbed.docx; personal contact numbers redacted for public archiving).

**5.** Normative Dataset, Codebook, and Reproducible Verification Scripts — Normative_Neonatal_Redox_51Controls_Wide_v14_DeIdentified.csv, Data_Dictionary_Codebook_v14.csv, IBM SPSS v31.0 and R v4.6.1 verification scripts (01_Article1_Clinical_Imaging_SPSS_v31_Final.sps, 02_Article2_Biochem_Normative_SPSS_v31_OptionA_Final.sps, 03_Advanced_SmallSample_cLDA_Perm_Bayes_R_v3_OptionA_AutoPath.R), and verified output log (R_Verification_Audit_Output_Log_Verified_OptionA.txt); internal pre-analytical QC dossiers and live formula audit workbooks are retained in the institutional Trial Master File.

**6.** Ethical Approval Letters — Retained confidentially with the Principal Investigator, funder (GCNg), and journal editorial offices upon request (not deposited publicly to protect HREC officials’ personal signatures and phone numbers).
