## Supplementary material for "Plasma redox profiles in healthy term Nigerian neonates and pharmacodynamic modulation by intravenous N-acetylcysteine in perinatal asphyxia: A multicentre, double-blind, randomised controlled trial": S1 Checklist

### S1 Checklist. Completed CONSORT 2025 checklist for randomised clinical trials.

| Section / Topic | Item No. | CONSORT 2025 Checklist Item Description | Reported in Manuscript (Section / Location) |
| --- | --- | --- | --- |
| **TITLE AND ABSTRACT** | | | |
| **Title and abstract** | **1a** | Identification as a randomised trial. | Title page (Title includes "multicentre, double-blind, randomised controlled trial"). |
| **Title and abstract** | **1b** | Structured summary of the trial design, methods, results, and conclusions. | Abstract (unstructured per PLOS ONE format; summarises design, methods, biochemical results, and conclusions; PACTR202409657658949). |
| **OPEN SCIENCE** | | | |
| **Trial registration** | **2** | Name of trial registry, identifying number (with URL) and date of registration. | Abstract (Trial registration line) and Materials and methods — Study design, setting, registration, and ethical approval (Pan African Clinical Trial Registry, pactr.samrc.ac.za, PACTR202409657658949). |
| **Protocol and statistical analysis plan** | **3** | Where the trial protocol and statistical analysis plan can be accessed. | Materials and methods — Study design, setting, registration, and ethical approval (S1 Protocol); Declarations — Data availability (ethics-approved study protocol and statistical verification scripts provided in S1 Protocol and openly archived on Zenodo, CC BY 4.0, DOI: 10.5281/zenodo.25033633). |
| **Data sharing** | **4** | Where and how the individual de-identified participant data (including data dictionary), statistical code and any other materials can be accessed. | Declarations — Data availability (de-identified normative dataset, data dictionary, SPSS v31.0 and R v4.6.1 scripts open on Zenodo, DOI: 10.5281/zenodo.25033633; de-identified 10-neonate RCT dataset under Restricted Access, DOI: 10.5281/zenodo.25036165). |
| **Funding and conflicts of interest** | **5a** | Sources of funding and other support (e.g., supply of drugs), and role of funders in the design, conduct, analysis and reporting of the trial. | Declarations — Funding (Gates Foundation via Grand Challenges Nigeria, Grant INV-045870 / Sub-grant GCNg25MNCH1SEED006; MDA reagents self-funded by VAA; funders had no role). |
| **Funding and conflicts of interest** | **5b** | Financial and other conflicts of interest of the manuscript authors. | Declarations — Competing interests ("The authors have declared that no competing interests exist."). |
| **INTRODUCTION** | | | |
| **Background and rationale** | **6** | Scientific background and explanation of rationale. | Introduction (paragraphs 1–4; burden of perinatal asphyxia in Nigeria, HELIX trial, redox-inflammatory biology, G6PD context, NAC rationale, and need for local normative benchmarks). |
| **Objectives** | **7** | Specific objectives related to benefits and harms. | Introduction (paragraph 5; three translational redox objectives specified; clinical safety/harms reported in companion manuscript under PACTR202409657658949). |
| **METHODS** | | | |
| **Patient and public involvement** | **8** | Details of patient or public involvement in the design, conduct and reporting of the trial. | Not applicable to laboratory biomarker design (no direct parent/public involvement in biochemical protocol design; parental feedback informed scale-up logistics in companion clinical report). |
| **Trial design** | **9** | Description of trial design including type of trial (e.g., parallel group, crossover), allocation ratio, and framework (e.g., superiority, equivalence, non-inferiority, exploratory). | Materials and methods — Study design, setting, registration, and ethical approval; Cohort architecture, eligibility, randomisation, and intervention (Seed-phase multicentre, parallel-group, 1:1 double-blind placebo-controlled RCT nested alongside a non-randomised healthy reference cohort). |
| **Changes to trial protocol** | **10** | Important changes to the trial after it commenced including any outcomes or analyses that were not prespecified, with reason. | Materials and methods — Study design, setting, registration, and ethical approval; Specimen handling, ultra-low cold-chain, and pre-analytical quality control; Biochemical assays, batch calibration, and dilution correction (administrative Seed-phase closure at $N = 10$; pre-unblinding undiluted $DF = 1$ primary restriction with S2 Table sensitivity; heated Total MDA designated sole primary peroxidation endpoint with Free/Protein-Bound MDA in S1 Table). |
| **Trial setting** | **11** | Settings (e.g., community, hospital) and locations (e.g., countries, sites) where the trial was conducted. | Materials and methods — Study design, setting, registration, and ethical approval (six public and faith-based referral hospitals in Ogun State, South-Western Nigeria: BUTH, OOUTH, FMC Abeokuta, SHH Lantoro, OAH Ijemo, SHA Ijaye). |

| Section / Topic | Item No. | CONSORT 2025 Checklist Item Description | Reported in Manuscript (Section / Location) |
| --- | --- | --- | --- |
| **Eligibility criteria** | **12a** | Eligibility criteria for participants. | Materials and methods — Cohort architecture, eligibility, randomisation, and intervention (separate inclusion/exclusion criteria for the 51 healthy reference neonates and 10 randomised asphyxiated term neonates). |
| **Eligibility criteria** | **12b** | If applicable, eligibility criteria for sites and for individuals delivering the interventions (e.g., surgeons, physiotherapists). | Materials and methods — Study design, setting, registration, and ethical approval; Cohort architecture, eligibility, randomisation, and intervention (referral hospitals with NICU/SCBU care and hospital pharmacists dispensing blinded syringes). |
| **Intervention and comparator** | **13** | Intervention and comparator with sufficient details to allow replication. If relevant, where additional materials describing the intervention and comparator can be accessed. | Materials and methods — Cohort architecture, eligibility, randomisation, and intervention (IV NAC 25 mg/kg/dose over 60 min q12h × 6 doses vs. volume-matched 0.9% saline placebo, initiated within 4–6 h of birth under uniform normothermic NICU care; full dosing protocol in S1 Protocol and on Zenodo DOI: 10.5281/zenodo.25033633). |
| **Outcomes** | **14** | Pre-specified primary and secondary outcomes, including the specific measurement variable, analysis metric, method of aggregation, and time point for each outcome. | Materials and methods — Biochemical assays, batch calibration, and dilution correction; Derived redox indices and statistical analysis (7 plasma biomarkers [GSH, Total MDA, T-SOD, CAT, GPx, NRF2, NF-κB] and 6 derived indices at 0, 24, 72, and 120 h; log-scale cLDA GMRs, interval deltas, AUCs, and 120 h reference-band convergence). |
| **Harms** | **15** | How harms were defined and assessed (e.g., systematically, non-systematically). | Materials and methods — Cohort architecture, eligibility, randomisation, and intervention; Specimen handling, ultra-low cold-chain, and pre-analytical quality control (neonatal blood-volume limit ≤ 3% per 24 h; prespecified coagulation/hypotension stopping rules noted; full clinical haemodynamic/PT safety bundle detailed in companion clinical manuscript). |
| **Sample size** | **16a** | How sample size was determined, including all assumptions supporting the sample size calculation. | Materials and methods — Study design, setting, registration, and ethical approval; Discussion (limitations); S1 Protocol (also archived at DOI: 10.5281/zenodo.25033633; finalised target 14 per arm after blinded midterm longitudinal-correlation re-estimation; Seed screening closed on pre-planned administrative date at N = 10 randomised neonates plus 51 assayed healthy controls). |
| **Sample size** | **16b** | Explanation of any interim analyses and stopping guidelines. | Materials and methods — Study design, setting, registration, and ethical approval; Cohort architecture, eligibility, randomisation, and intervention (no unblinded efficacy interim analysis; screening closed blind to outcomes on administrative grant date; prespecified individual safety stopping rules for PT > 18 s or refractory hypotension). |
| **Randomisation: Sequence generation** | **17a** | Who generated the random allocation sequence and the method used. | Materials and methods — Cohort architecture, eligibility, randomisation, and intervention (computer-generated sequence held centrally by an investigator independent of clinical care). |
| **Randomisation: Sequence generation** | **17b** | Type of randomisation and details of any restriction (e.g., stratification, blocking and block size). | Materials and methods — Cohort architecture, eligibility, randomisation, and intervention (1:1 allocation using variable permuted blocks of sizes 4 and 6). |
| **Allocation concealment mechanism** | **18** | Mechanism used to implement the random allocation sequence, describing any steps to conceal the sequence until interventions were assigned. | Materials and methods — Cohort architecture, eligibility, randomisation, and intervention (central telephone allocation directly to hospital pharmacist, who dispensed identical syringes labelled solely with the study ID). |
| **Implementation** | **19** | Whether the personnel who enrolled and those who assigned participants to the interventions had access to the random allocation sequence. | Materials and methods — Cohort architecture, eligibility, randomisation, and intervention (central allocator independent of clinical care held the sequence; enrolling site teams had no access). |
| **Blinding** | **20a** | Who was blinded after assignment to interventions (e.g., participants, care providers, outcome assessors, data analysts). | Materials and methods — Cohort architecture, eligibility, randomisation, and intervention; Biochemical assays, batch calibration, and dilution correction (parents, clinicians, nurses, laboratory personnel, and analysts blinded until database lock). |
| **Blinding** | **20b** | If blinded, how blinding was achieved and description of the similarity of interventions. | Materials and methods — Cohort architecture, eligibility, randomisation, and intervention (identical syringes containing volume-matched 0.9% normal saline or reconstituted IV NAC labelled solely with study ID). |
| **Statistical methods** | **21a** | Statistical methods used to compare groups for primary and secondary outcomes, including harms. | Materials and methods — Derived redox indices and statistical analysis (REML cLDA mixed-effects models with Kenward–Roger df on log-transformed biomarkers across 24–72 h and 24–120 h; exact two-sided permutation tests; exact MWU; Bayesian posterior probabilities; Wilcoxon signed-rank; batch-stratified van Elteren tests; SPSS v31.0 and R v4.6.1). |

| Section / Topic | Item No. | CONSORT 2025 Checklist Item Description | Reported in Manuscript (Section / Location) |
| --- | --- | --- | --- |
| **Statistical methods** | **21b** | Definition of who is included in each analysis (e.g., all randomised participants), and in which group. | Materials and methods — Cohort architecture, eligibility, randomisation, and intervention; Derived redox indices and statistical analysis (primary ITT estimand $N = 10$ [5 NAC, 5 Placebo]; Per-Protocol sensitivity $N = 9$ excluding 1 post-enrolment maternal HIV-exposed NAC infant; non-lysed 120 h sensitivity $n = 8$; non-randomised healthy reference cohort $N = 51$ analysed separately). |
| **Statistical methods** | **21c** | How missing data were handled in the analysis. | Materials and methods — Cohort architecture, eligibility, randomisation, and intervention; Derived redox indices and statistical analysis; Discussion (REML cLDA retains all randomised neonates under MAR; attrition audits confirmed no baseline bias for unpaired healthy controls). |
| **Statistical methods** | **21d** | Methods for any additional analyses (e.g., subgroup and sensitivity analyses), distinguishing prespecified from post-hoc. | Materials and methods — Specimen handling, ultra-low cold-chain, and pre-analytical quality control; Derived redox indices and statistical analysis; S1 Table; S2 Table (non-lysed 120 h sensitivity, $DF = 1$ vs. combined $DF = 1 + 10$ dilution audit, batch-stratified van Elteren tests, exploratory Free/Protein-Bound MDA sub-fractions, and 120 h reference-band convergence). |
| **RESULTS** | | | |
| **Participant flow, including flow diagram** | **22a** | For each group, the numbers of participants who were randomly assigned, received intended intervention, and were analysed for the primary outcome. | Fig 1 (CONSORT 2025 biochemical cohort and specimen flow diagram); Materials and methods — Cohort architecture, eligibility, randomisation, and intervention; Specimen handling, ultra-low cold-chain, and pre-analytical quality control; Results — Cohort characteristics and sampling completeness; Tables 1, 4–6 (61 assayed neonates / 120 audited specimens from 149 raw plate rows: 51 healthy controls [84 samples] + 10 randomised asphyxiated neonates [5 NAC / 17 samples, 5 Placebo / 19 samples]). |
| **Participant flow, including flow diagram** | **22b** | For each group, losses and exclusions after randomisation, together with reasons. | Fig 1; Materials and methods — Cohort architecture, eligibility, randomisation, and intervention; Specimen handling, ultra-low cold-chain, and pre-analytical quality control; Results — Longitudinal redox and inflammatory responses; Table 4 (1 NAC excluded from PP for post-enrolment maternal HIV exposure; 1 NAC discharged prior to 120 h draw; 1 Placebo stopped after Dose 3 for asymptomatic PT 40.9 s but continued sampling under ITT; 1 Placebo 120 h specimen visibly haemolysed). |
| **Recruitment** | **23a** | Dates defining the periods of recruitment and follow-up for outcomes of benefits and harms. | Materials and methods — Study design, setting, registration, and ethical approval (recruitment 16 March to 29 October 2026; asphyxiated neonates enrolled 22 April to 1 October 2026; screening closed 10 November 2026; database lock and unblinding November 2026). |
| **Recruitment** | **23b** | If relevant, why the trial ended or was stopped. | Materials and methods — Study design, setting, registration, and ethical approval; Discussion (limitations) (Seed-phase screening closed on the pre-planned administrative grant date, blind to outcome data, to inform a statewide proof-of-concept scale-up trial). |
| **Intervention and comparator delivery** | **24a** | Intervention and comparator as they were actually administered (including adherence and fidelity). | Materials and methods — Cohort architecture, eligibility, randomisation, and intervention (IV NAC 25 mg/kg q12h × 6 doses vs. saline placebo; 1 placebo neonate had Doses 4–6 withheld under prespecified coagulation safety rule; full dosing audit in companion clinical manuscript). |
| **Intervention and comparator delivery** | **24b** | Concomitant care received during the trial for each group. | Materials and methods — Cohort architecture, eligibility, randomisation, and intervention (uniform standard supportive normothermic NICU care across both arms; therapeutic hypothermia unavailable; 1 placebo neonate received FFP + vitamin $K_1$ for asymptomatic PT prolongation). |
| **Baseline data** | **25** | A table showing baseline demographic and clinical characteristics for each group. | Results — Cohort characteristics and sampling completeness; Table 1 (baseline demographics and clinical characteristics for healthy reference cohort [$N = 51$] and randomised asphyxia cohort [$N = 10$]; arm-level RCT clinical baseline table in companion clinical manuscript; 0 h biomarker baselines by arm in Table 4). |
| **Numbers analysed, outcomes and estimation** | **26** | For each primary and secondary outcome, by group: number included in analysis, number with available data at each time point, result per group, and estimated effect size with precision (95% CI). | Results — Normative plasma redox distributions; Acute redox-inflammatory signatures; Longitudinal redox and inflammatory responses; Tables 2–6; Fig 2; Fig 3 (explicit sample sizes at every timepoint, means ± SD, medians [IQR], cLDA GMRs with 95% CIs and Kenward–Roger df, mean differences with 95% CIs, exact permutation p-values, and Bayesian P[benefit]). |

| Section / Topic | Item No. | CONSORT 2025 Checklist Item Description | Reported in Manuscript (Section / Location) |
| --- | --- | --- | --- |
| **Harms** | **27** | All harms or unintended events in each group. | Materials and methods — Cohort architecture, eligibility, randomisation, and intervention (asymptomatic PT 40.9 s at 35 h in 1 placebo neonate resolved with FFP + vitamin $K_1$ without bleeding; zero NAC-arm stopping-rule events; complete safety and adverse-event table reported in companion clinical manuscript). |
| **Ancillary analyses** | **28** | Any other analyses performed, including subgroup and sensitivity analyses, distinguishing pre-specified from post-hoc. | Results — Longitudinal redox and inflammatory responses; Tables 3, 5, 6; S1 Table; S2 Table (non-lysed 120 h sensitivity, strict DF = 1 vs. combined DF = 1 + 10 dilution audit, batch-stratified van Elteren tests, post-thaw GSH assay-order audit, exploratory Free/Protein-Bound MDA sub-fractions, and 120 h healthy reference-band convergence). |
| **DISCUSSION** | | | |
| **Interpretation** | **29** | Interpretation consistent with results, balancing benefits and harms, and considering other relevant evidence. | Discussion (paragraphs 1–6) and Conclusions (contextualises normative benchmarks, hypoxia–reperfusion coupling, dual-window NAC target engagement, extracellular plasma GSH pre-analytics, and finite-sample Kenward–Roger correction). |
| **Limitations** | **30** | Trial limitations, addressing sources of potential bias, imprecision, generalisability, and, if relevant, multiplicity of analyses. | Discussion (paragraph 7; explicitly addresses small N = 10 randomised cohort, wide CIs, nominal unadjusted p-values, CLSI EP28-A3c reference-interval sample threshold, 120 h attrition/haemolysis, colorimetric TBARS vs. LC-MS/MS, 1:10 dilution amplification, and plasma protein vs. deferred RT-qPCR scope). |

*Citation: Hopewell S, Chan AW, Collins GS, Hróbjartsson A, Moher D, Schulz KF, et al. CONSORT 2025 statement: updated guideline for reporting randomised trials. BMJ. 2025;389:e081123. doi:10.1136/bmj-2024-081123. Notes: Per PLOS ONE clinical trial submission guidance, item locations are keyed to exact manuscript sections, subheadings, tables, and supporting information rather than draft page numbers. This translational biochemical manuscript arises from PACTR202409657658949; primary clinical safety, bedside neurological recovery, and quantitative cranial neuroimaging endpoints are reported separately in a concurrently submitted companion clinical pilot trial manuscript with zero overlap in primary endpoints, tables, or figures.*
