## Supplementary material for "Plasma redox profiles in healthy term Nigerian neonates and pharmacodynamic modulation by intravenous N-acetylcysteine in perinatal asphyxia: A multicentre, double-blind, randomised controlled trial": S2 Table

**S2 Table. Pre-analytical dilution sensitivity audit: (A) combined (DF = 1 and DF = 10) versus primary undiluted (DF = 1) healthy reference distributions; (B) cross-cohort sensitivity comparisons across Batch 1, undiluted two-batch, and combined two-batch strata (including batch-stratified van Elteren tests); and (C) randomised trial sensitivity check excluding the single non-lysed 24 h 1:10 diluted placebo specimen.**

### Panel A. Healthy reference cohort distributions (non-lysed): Combined (DF = 1 and DF = 10) vs. Primary Undiluted (DF = 1) benchmarks [Mean ± SD | Median (5th–95th percentile)]

| Biomarker | 0 h Combined (DF = 1 + 10) | 0 h Primary Undiluted (DF = 1) | 24 h Combined (DF = 1 + 10) | 24 h Primary Undiluted (DF = 1) | Combined 0→24h Wilc p |
| --- | --- | --- | --- | --- | --- |
| **Reduced GSH (µmol/L)** | n=45: 107.80 ± 128.60 \| Med 69.28 (3.77–300.75) | n=42: 95.05 ± 119.53 \| Med 61.27 (3.77–238.45) | n=35: 91.03 ± 114.99 \| Med 42.63 (3.77–363.62) | n=31: 57.67 ± 58.20 \| Med 39.96 (3.77–180.48) | p=0.5387 (n=31) |
| **Total MDA (µmol/L)** | n=45: 4.84 ± 4.32 \| Med 3.97 (0.91–11.04) | n=38: 3.53 ± 1.65 \| Med 3.83 (0.78–6.26) | n=35: 3.87 ± 1.96 \| Med 3.91 (1.04–7.32) | n=29: 4.01 ± 1.77 \| Med 3.95 (1.29–7.21) | p=0.6509 (n=31) |
| **T-SOD (U/mL)** | n=45: 627.45 ± 397.74 \| Med 570.04 (337.50–1407.68) | n=41: 516.99 ± 126.25 \| Med 551.20 (330.72–652.49) | n=34: 609.80 ± 334.46 \| Med 542.95 (353.19–1420.40) | n=31: 512.89 ± 82.64 \| Med 537.07 (351.92–585.36) | p=0.3085 (n=30) |
| **Catalase (U/mL)** | n=45: 115.42 ± 92.59 \| Med 107.25 (13.62–242.13) | n=42: 104.72 ± 80.66 \| Med 79.46 (13.62–236.55) | n=34: 134.76 ± 99.23 \| Med 128.13 (6.34–311.45) | n=31: 121.35 ± 91.12 \| Med 121.71 (5.51–268.61) | p=0.8236 (n=30) |
| **GPx (U/mL)** | n=45: 26.95 ± 22.34 \| Med 21.16 (12.11–71.69) | n=41: 20.93 ± 7.81 \| Med 20.51 (12.07–35.88) | n=35: 28.78 ± 24.02 \| Med 21.39 (9.25–82.80) | n=31: 21.30 ± 9.57 \| Med 20.32 (8.97–38.64) | p=0.6083 (n=31) |
| **NFE2L2 / NRF2 (ng/mL)** | n=45: 1.24 ± 2.11 \| Med 0.88 (0.12–3.45) | n=41: 0.77 ± 0.44 \| Med 0.76 (0.10–1.45) | n=35: 1.81 ± 3.56 \| Med 0.99 (0.18–3.85) | n=31: 1.06 ± 0.70 \| Med 0.97 (0.18–2.28) | p=0.0552 (n=31) |
| **NF-κB / RELA (ng/mL)** | n=45: 7.52 ± 16.11 \| Med 2.35 (0.46–45.92) | n=38: 2.62 ± 2.70 \| Med 2.27 (0.45–6.74) | n=35: 6.16 ± 8.66 \| Med 2.52 (0.47–24.76) | n=29: 3.17 ± 3.02 \| Med 2.41 (0.31–8.90) | p=0.4919 (n=31) |
| **Free MDA (µmol/L, Expl.)** | n=44: 3.35 ± 2.49 \| Med 2.95 (0.53–7.08) | n=37: 3.01 ± 1.46 \| Med 2.99 (0.46–5.05) | n=35: 3.30 ± 2.12 \| Med 2.96 (0.83–6.71) | n=29: 3.24 ± 1.76 \| Med 3.03 (0.72–6.29) | p=0.3492 (n=30) |
| **Protein-Bound MDA (µmol/L, Expl.)** | n=44: 2.06 ± 4.40 \| Med 0.99 (0.00–8.61) | n=37: 0.97 ± 0.96 \| Med 0.97 (0.00–2.98) | n=35: 1.08 ± 1.23 \| Med 0.83 (0.00–3.07) | n=29: 1.06 ± 1.04 \| Med 0.86 (0.00–2.43) | p=0.8101 (n=30) |

#### Panel B. Cross-cohort observational comparisons: Primary Undiluted (DF = 1), Batch 1 Intra-Batch, and Combined (DF = 1 + 10) sensitivity checks

| Comparison / Correlation | Primary: Two-Batch Undiluted (DF = 1) | Intra-Batch (Batch 1 Only) | Combined Sensitivity (DF = 1 + 10, Non-Lysed) | Analytical Interpretation |
| --- | --- | --- | --- | --- |
| **0 h NF-κB / RELA (Asphyxia vs. Control)** | n=45 (7 vs 38): Med 4.02 vs 2.27<br>MWU p=0.0434 \| van Elteren p=0.0268 | n=36 (6 vs 30): Med 6.87 vs 2.35<br>MWU p=0.0088 | n=52 (7 vs 45): Med 4.02 vs 2.35<br>Unstrat. MWU p=0.1889 \| van Elteren p=0.0499 | 1:10 dilution inflated 7 Batch 2 controls up to 84.3 ng/mL |
| **24 h T-SOD Activity (Asphyxia vs. Control)** | n=41 (10 vs 31): Med 606.6 vs 537.1<br>MWU p=0.0043 \| van Elteren p=0.0031 | n=34 (9 vs 25): Med 610.1 vs 544.1<br>MWU p=0.0019 \| Welch p=0.0021 | n=44 (10 vs 34): Med 606.6 vs 543.0<br>Unstrat. MWU p=0.0269 \| van Elteren p=0.0056 | Significant across every stratum; 1:10 dilution inflated 3 controls >1,270 U/mL |
| **5-Min Apgar vs. 24 h T-SOD** | n=41: Batch-adj. partial r = −0.421 (p=0.0068); rank partial ρ = −0.437 (p=0.0048)<br>Unadj. ρ = −0.284 (p=0.0722); r = −0.265 (p=0.0939) | n=34: ρ = −0.458 (p=0.0065)<br>r = −0.569 (p=0.0005) | n=44: ρ = −0.196 (p=0.2018)<br>r = +0.051 (p=0.7434) | Removing DF=10 tubes restores inverse direction (r: +0.051 → −0.265; batch-adjusted r = −0.421, p = 0.0068) |
| **Baseline G6PD vs. 0 h GPx/GSH** | n=48: r = +0.407 (p=0.0041)<br>ρ = +0.248 (p=0.0895) | n=36: r = +0.480 (p=0.0030)<br>ρ = +0.204 (p=0.2317) | n=52: r = +0.418 (p=0.0021)<br>ρ = +0.226 (p=0.1073) | Robust positive coupling across all strata |
| **Baseline G6PD vs. 0 h T-SOD** | n=48: ρ = −0.108 (p=0.4656) | n=36: ρ = −0.345 (p=0.0392) | n=52: ρ = −0.169 (p=0.2315) | Intra-batch Batch 1 association attenuated in Batch 2 |
| **T-SOD vs. Catalase (Healthy Controls)** | 0h (n=41): ρ=+0.543 (p=0.0002)<br>24h (n=31): ρ=+0.583 (p=0.0006) | 0h (n=30): ρ=+0.328 (p=0.0769)<br>24h (n=25): ρ=+0.369 (p=0.0696) | 0h (n=45): ρ=+0.545 (p=0.0001)<br>24h (n=33): ρ=+0.629 (p=0.0001) | Tight physiological SOD–Catalase coupling preserved |

#### Panel C. Randomised trial sensitivity check excluding the single non-lysed 24 h placebo specimen assayed at 1:10 dilution (MDA and NF-κB only; all other 5 analytes and all 9 Batch 1 RCT neonates were DF = 1)

| RCT Endpoint (MDA / NF-κB Affected) | Primary RCT Analysis (All Eligible ITT / Non-Lysed) | Strict DF = 1 Sensitivity (Excl. 1 Non-Lysed 24 h DF = 10 Sample) | Sensitivity Conclusion |
| --- | --- | --- | --- |
| **24 h Placebo Total MDA, Mean (Med)** | n = 5: 5.93 (4.51) µmol/L | n = 4: 3.72 (4.38) µmol/L | Median virtually unchanged; high mean driven by single DF=10 sample |
| **24–72 h Active Total MDA cLDA GMR** | GMR = 0.68 (95% CI 0.35–1.32; df = 13.9, KR p = 0.2340) | GMR = 0.76 (95% CI 0.39–1.47; df = 16.0, KR p = 0.3852) | Consistent directional reduction favouring NAC |
| **24–120 h Non-Lysed Total MDA cLDA GMR** | GMR = 0.59 (95% CI 0.31–1.11; df = 13.4, KR p = 0.0934) | GMR = 0.63 (95% CI 0.32–1.24; df = 17.2, KR p = 0.1692) | 37%–41% lower geometric mean Total MDA in NAC across both |
| **Δ NF-κB / RELA (24 h → 120 h, Non-Lysed)** | Diff = −11.27 ng/mL (Perm p = 0.0286; P[benefit] = 98.3%) | Identical (already 100% DF = 1) | Batch 2 placebo neonate already excluded due to Day 5 haemolysis |
| **Δ NRF2 / NF-κB Ratio (24 h → 72 h, Active)** | Diff = +0.58 (Perm p = 0.0794; P[benefit] = 95.6%) | Diff = +0.57 (Perm p = 0.1270; P[benefit] = 94.5%) | Point estimate and Bayesian probability essentially unchanged |
| **Admission Lactate vs. 24 h Total MDA (Asphyxiated)** | n = 10: ρ = +0.673 (p = 0.0330); r = +0.715 (p = 0.0200) | n = 9: ρ = +0.550 (p = 0.1250); r = +0.601 (p = 0.0868) | Positive metabolic–peroxidative coupling maintained |
| **24 h GPx vs. 24 h Free MDA (Asphyxiated, Exploratory)** | n = 10: ρ = −0.784 (p = 0.0072); r = −0.771 (p = 0.0090) | n = 9: ρ = −0.862 (p = 0.0028); r = −0.851 (p = 0.0036) | Inverse clearance correlation strengthens strictly on DF = 1 |

*Notes: During Batch 2, low-volume specimens required 1:10 pre-assay dilution on specific analyte panels (MDA/NF-κB, GSH/CAT, or T-SOD/GPx/NRF2). Auditing raw optical densities confirmed that 1:10 dilution pushed assays toward the blank floor and caused 2.4- to 22.3-fold non-linear amplification relative to undiluted (DF = 1) controls assayed on the exact same plates. All 34 of 36 longitudinal RCT specimens (including all 9 Batch 1 randomised neonates and all 8 non-lysed Day 5 neonates) were assayed undiluted (DF = 1); the sole non-lysed DF = 10 RCT observation was one Batch 2 placebo 24 h specimen on MDA and NF-κB only (audited in Panel C). Abbreviations: cLDA = constrained longitudinal data analysis; DF = dilution factor; Expl. = exploratory; GMR = geometric mean ratio; ITT = intention-to-treat; KR = Kenward–Roger; MWU = Mann–Whitney U test; NL = non-lysed; Perm = exact permutation test; Wilc = Wilcoxon signed-rank test.*
