## Supplementary material for "Plasma redox profiles in healthy term Nigerian neonates and pharmacodynamic modulation by intravenous N-acetylcysteine in perinatal asphyxia: A multicentre, double-blind, randomised controlled trial": S2 Table

### S1 Table. Exploratory malondialdehyde sub-fractions (room-temperature Free MDA and derived Protein-Bound MDA) in undiluted healthy term controls and randomised asphyxiated neonates.

#### Panel A. Undiluted (DF = 1), non-lysed healthy term Nigerian neonates (0 h and 24 h)

| Exploratory MDA Sub-Fraction (μmol/L) | 0 h n | 0 h Mean ± SD | 0 h Median (IQR)<br>[5th–95th] | 24 h n | 24 h Mean ± SD | 24 h Median (IQR)<br>[5th–95th] | Paired Wilc p<br>(n = 24) |
| --- | --- | --- | --- | --- | --- | --- | --- |
| **Free MDA (25°C, room-temperature)** | 37 | 3.01 ± 1.46 | 2.99 (2.31–3.82)<br>[0.46–5.05] | 29 | 3.24 ± 1.76 | 3.03 (2.24–4.62)<br>[0.72–6.29] | 0.3596 |
| **Protein-Bound MDA (max[0, Total − Free])** | 37 | 0.97 ± 0.96 | 0.97 (0.00–1.42)<br>[0.00–2.98] | 29 | 1.06 ± 1.04 | 0.86 (0.18–1.51)<br>[0.00–2.43] | 0.4654 |

#### Panel B. Longitudinal trajectories in randomised asphyxiated neonates (mean ± SD [median], μmol/L)

| Exploratory Sub-Fraction | Arm | 0 h<br>(NAC n=3; Pla n=4) | 24 h<br>(NAC n=5; Pla n=5) | 72 h<br>(NAC n=5; Pla n=5) | 120 h ITT<br>(NAC n=4; Pla n=5) | 120 h NL†<br>(Placebo n=4) | 120 h Exact MWU p<br>(ITT / Non-Lysed) |
| --- | --- | --- | --- | --- | --- | --- | --- |
| **Free MDA (μmol/L)** | NAC | 4.38 ± 2.75<br>(4.04) | 3.02 ± 1.99<br>(2.92) | 2.82 ± 1.89<br>(3.21) | 3.92 ± 1.96<br>(3.07) | *Same as ITT* | 0.5556 / 0.8857 |
| | Placebo | 1.77 ± 1.07<br>(2.02) | 3.33 ± 1.91<br>(3.21) | 2.98 ± 1.00<br>(2.94) | 6.88 ± 6.38*<br>(3.80) | 4.09 ± 1.54<br>(3.73) | — |
| **Protein-Bound MDA (μmol/L)** | NAC | 0.92 ± 0.82<br>(1.19) | 1.06 ± 1.22<br>(0.82) | 0.84 ± 1.18<br>(0.00) | 0.33 ± 0.39<br>(0.31) | *Same as ITT* | 0.0635 / 0.1143 |
| | Placebo | 1.29 ± 1.27<br>(1.08) | 2.60 ± 3.46<br>(1.04) | 0.64 ± 0.83<br>(0.36) | 9.79 ± 19.14*<br>(1.23) | 1.24 ± 0.93<br>(1.10) | — |

*Notes: Heated Total MDA (65°C acid hydrolysis) served as the sole primary lipid peroxidation endpoint (Tables 2, 4, 5, and 6). Room-temperature Free MDA (25°C) and derived Protein-Bound MDA (max[0, Total MDA − Free MDA]) are reported here as exploratory sub-fractions to avoid compounded subtraction variance and multiplicity. Values in Panel B are arithmetic mean ± SD with median in parentheses on the line below. *Placebo 120 h ITT (n = 5) includes one visibly haemolysed specimen. †Non-lysed sensitivity column excludes that single visibly haemolysed specimen (n = 4 Placebo; n = 4 NAC). All p-values are two-sided, nominal, and unadjusted. Abbreviations: DF = dilution factor; IQR = interquartile range; ITT = intention-to-treat; MDA = malondialdehyde; MWU = Mann–Whitney U test; NAC = N-acetylcysteine; NL = non-lysed; Wilc = Wilcoxon signed-rank test.*
